# Inequalities in mental health among adolescents in the North of England: A mixed methods and intersectional approach using I-MAIHDA

**DOI:** 10.64898/2026.12.10.26370138

**Authors:** Laura Tinner, George Leckie, Clare Evans, Daniel Holman, Andrew Bell, Dario Moreno Agostino

**Affiliations:** University of Bristol; University of Oregon; University of Sheffield; University College London

## Abstract

**Background:** Adolescent mental health inequalities are shaped by intersecting social positions, yet these are often examined separately. We used an intersectional mixed methods approach to examine these inequalities in Bradford, England.

**Methods:** Qualitative workshops and interviews with young people aged 16–25 (n=22) informed Intersectional Multilevel Analysis of Individual Heterogeneity and Discriminatory Accuracy (I-MAIHDA) using Born in Bradford Age of Wonder data (2022–2025). Intersectional strata comprised gender, ethnicity, free school meal eligibility, religion and migration status. Qualitative data were revisited alongside quantitative findings, with a further workshop (n=21) informing interpretation.

**Results:** Analyses included 9,719 adolescents across 95 strata for anxiety and depression and 11,658 across 96 strata for mental wellbeing. Between-stratum differences accounted for 13.5% and 7.4% of outcome variation, respectively, with additive main effects explaining 93.2% and 94.8% of between-stratum variance. Boys reported fewer anxiety and depression symptoms (B=−9.22, 95% CI −10.28 to −8.15) and higher wellbeing (B=1.98, 95% CI 1.72 to 2.25). White adolescents reported more symptoms than Asian/Asian British adolescents (B=1.62, 95% CI 0.03–3.22). Muslim religious affiliation was associated with fewer symptoms and higher wellbeing, and free school meal eligibility with poorer wellbeing. Residual non-additive effects were modest. Young people’s accounts highlighted how community belonging and support coexisted with discrimination and gendered expectations, complicating interpretations of quantitative patterns.

**Conclusions:** Integrating intersectional quantitative analysis with young people’s accounts contextualised mental health inequalities, highlighting the importance of addressing their wider social and structural determinants.

## Introduction

Poor mental health in adolescence is a major public health concern, with outcomes shaped by social, economic, political, historical and environmental conditions (Allen et al. 2014, Solmi et al. 2022). Yet research and practice often prioritise individual responsibility, behaviour change, and treatment, paying insufficient attention to the structural conditions producing inequalities (Esposito and Perez 2014, Heard et al. 2020). This has prompted calls for theoretical approaches that better account for the social determinants of health and interconnected systems of power (Bauer 2014, Baum and Fisher 2014, Kapilashrami et al. 2015). Intersectionality offers one such framework, providing an approach to understanding how mental health inequalities are shaped by intersecting social positions and systems of power.

Intersectionality considers social positions (e.g., gender, age, race/ethnicity and socioeconomic position) as interdependent and mutually constituted (Bowleg 2012, Collins 2015). Rooted in Black Feminist thought and activism (Combahee River Collective 1983, Crenshaw 1989, Collins 1998), intersectionality recognises that people’s experiences are shaped by their positioning within interconnected systems of power, privilege, and oppression. Experiences at particular intersections therefore cannot be understood by considering social positions or associated systems of power separately (Moreno-Agostino et al. 2023). Applied to adolescent mental health, this perspective draws attention to how exposure to discrimination, social expectations, access to resources and opportunities for belonging may be shaped by young people’s positioning within multiple social relations. These processes can generate experiences of both advantage and disadvantage, which may differ across social and geographical contexts (Bauer 2014). By attending to the multidimensional and structural nature of health inequalities, intersectionality “provides a scalpel for policies rather than the current hatchet” (Sen et al. 2009). Intersectionality also draws attention to shared structures of oppression across social groups, creating opportunities for collective action and broader structural change (Collins 2015).

A growing body of empirical research has applied intersectional approaches to adolescent mental health, identifying inequalities across combinations of gender, ethnicity, socioeconomic position and migration background. Studies using intersectional Multilevel Analysis of Individual Heterogeneity and Discriminatory Accuracy (I-MAIHDA) have examined depressive symptoms and mental wellbeing across multiple social positions (Evans and Erickson 2019, Kern et al. 2020, Moreno-Agostino et al. 2023, Gustafsson et al. 2025). These studies have shown large inequalities across multiple axes of positionality, and the patterns of inequality have largely followed additive expectations, with some standout ’departures’ (interactions). For example, Kern et al. (2020) identified variation in intersectional patterns of adolescent wellbeing across European countries, highlighting the importance of wider social and policy environments. Such findings demonstrate the value of examining multiple social positions simultaneously, while raising questions about how observed statistical patterns relate to the interconnected social processes emphasised by intersectionality theory.

Alongside this growing intersectional literature, research has consistently identified inequalities in adolescent mental health across social dimensions. Recent evidence suggests a growing gender disparity, driven by worsening internalising symptoms (anxiety, self-harming behaviours and depressive symptoms) among young women and girls (de Looze et al. 2025), while contradictorily, young men are overrepresented in suicide statistics (Weaver et al. 2025). Socioeconomic disadvantage is consistently associated with poorer outcomes (Hazell et al. 2022). However, patterns of ethnic inequalities are more contradictory. Despite greater exposure to socioeconomic disadvantage and racial discrimination, young people from some minoritised ethnic groups report comparable or better mental health outcomes than their White British peers (Goodman et al. 2008, Ahmad et al. 2022). Recent analysis of the #BeeWell cohort similarly identified comparatively favourable mental wellbeing among several minoritised ethnic groups, while finding that discrimination and bullying were associated with poorer wellbeing, with some associations varying by ethnicity (Stepanous et al. 2025). Research using the Born in Bradford AoW cohort has similarly identified comparatively favourable mental health outcomes among adolescents of Pakistani heritage despite greater socioeconomic disadvantage (Lewer et al. 2026). These associations also varied by sex, with ethnic differences generally more pronounced among girls than boys (Lewer et al. 2026).

Several explanations have been proposed for these patterns, including family and community support, cultural identity, religious participation, neighbourhood ethnic density and differences in how mental health is understood and reported (Goodman et al. 2008, Jun et al. 2020, Ahmad et al. 2022). However, these explanations may overlook how experiences of belonging, discrimination and social expectations are shaped by interconnected systems of power (Collins 2015). An intersectional perspective provides a framework for understanding how these processes operate together to produce mental health inequalities across different social positions.

Although intersectionality offers considerable potential for mixed-methods research, quantitative and qualitative applications have largely developed separately (Harari and Lee 2021, Holman et al. 2022). Within population health, quantitative approaches have often reduced intersectionality to comparisons between social categories, with limited attention to structural and relational processes through which inequalities are produced (Kapilashrami et al. 2015, Fehrenbacher and Patel 2020). While I-MAIHDA enables the examination of inequalities across multiple social positions, it cannot directly capture how these patterns arise (Evans et al. 2024).

Integrating quantitative analyses with young people’s qualitative accounts offers opportunities to develop a more contextualised understanding of adolescent mental health inequalities, including how social positions are experienced through relationships and wider structural conditions.

Bradford provides an interesting context for examining adolescent mental health inequalities. Located in the north of England, the city experiences substantial socioeconomic and health inequalities, alongside considerable ethnic and cultural diversity (Shire et al. 2025). Approximately 36.0% of secondary school pupils are of Pakistani ethnicity, while 37.8% are eligible for free school meals, compared with 28.9% nationally (Department for Education 2025). Bradford is also home to the internationally recognised Born in Bradford cohort, now extended through Age of Wonder (AoW), a large-scale study of adolescent health and wellbeing (Shire et al. 2025). The city’s social and demographic context provides an opportunity to examine how intersecting social positions relate to mental health outcomes and how young people understand and experience these inequalities.

This study combines I-MAIHDA with participatory qualitative research to examine intersectional inequalities in anxiety and depressive symptoms and mental wellbeing among adolescents in Bradford. To our knowledge, this is the first study to iteratively integrate these approaches, drawing on young people’s perspectives to both inform the quantitative analysis and contextualise its findings.

## Research aims

Our aims are to:

1. Explore young people’s perspectives on how intersecting social positions and wider social and structural conditions shape adolescent mental health inequalities.
2. Quantitatively examine inequalities in anxiety and depressive symptoms and mental wellbeing across intersecting social positions, including the extent to which patterns reflect additive associations or departures from additive expectations.
3. Integrate quantitative patterns with young people’s qualitative experiences and interpretations to develop a more contextualised understanding of intersectional mental health inequalities.

## 2. Methods

### 2.1. Study design

This iterative mixed-methods study comprised three components: (1) creative qualitative workshops and reflective interviews exploring mental health inequalities and informing stratum variable selection; (2) cross-sectional I-MAIHDA of the Born in Bradford Age of Wonder cohort; and (3) a participatory online workshop informing interpretation of the quantitative findings. This paper emphasises the quantitative evidence, with in-depth qualitative analyses reported elsewhere. Figure 1 illustrates the study design and analytical sequence.

**Figure 1:**
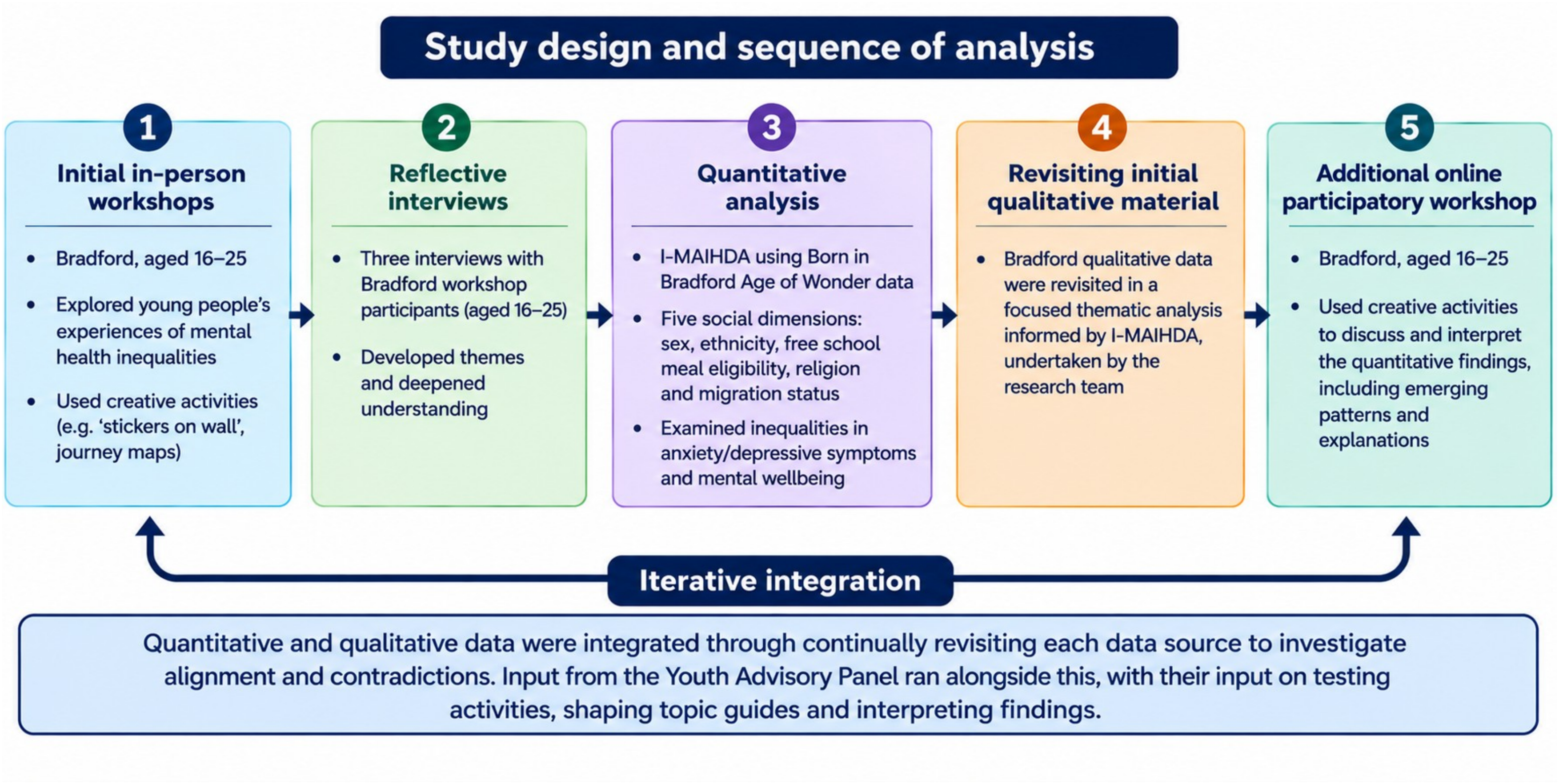
Study design.

### 2.2. Quantitative data source and participants

Quantitative analyses used data from the Born in Bradford (BiB) Age of Wonder (AoW) study, an ongoing prospective adolescent cohort in Bradford, northern England. The present study used questionnaire data collected in mainstream secondary schools from two survey waves in academic years 2022/23 and 2024/25 from year groups 8-10 (ages 12-15). Further details of the cohort design and data collection procedures are published elsewhere (Shire et al. 2025).

For participants contributing data at both survey waves, the earliest eligible observation was retained for each outcome-specific analysis. Analyses were restricted to participants with complete data for the relevant outcome and intersectional strata variables. Participant flow and missingness assessments are reported in Supplementary Material Section 1.

### 2.3. Measures

#### Mental health outcomes

Two mental health outcomes were examined: symptoms of anxiety and depression, measured using the 25-item Revised Children’s Anxiety and Depression Scale (RCADS-25), and mental wellbeing, measured using the seven-item Short Warwick–Edinburgh Mental Wellbeing Scale (SWEMWBS).

RCADS-25 items were scored from 0 (Never) to 3 (Always), yielding a total score of 0–75, with higher scores indicating greater anxiety and depressive symptoms (Ebesutani et al. 2017). Raw rather than age- and sex-standardised scores were analysed to preserve variation across intersectional strata. SWEMWBS items were scored on a five-point scale and summed to produce scores of 7–35, with higher scores indicating greater mental wellbeing (Ringdal et al. 2018).

RCADS was administered to year groups 7-11 (ages 11-16 in 2022–23 and to year groups 8 and 10 (ages 12 – 15) thereafter, whereas SWEMWBS was administered to all year groups at each wave.

#### Intersectional strata variables

Five social dimensions were selected based on intersectionality theory, previous research and priorities identified by young people during the qualitative workshops: gender, ethnicity, socioeconomic position, religion, and migration status.

Sex was recorded in school data as female or male and used as the closest available proxy for gender, which young people identified as important during the qualitative research. We use the terms ‘gender’, ‘boys’ and ‘girls’ throughout the analysis, while recognising that school-recorded sex does not capture gender identity or experiences of gendered inequality. Consistent with an intercategorical intersectional approach (Bauer and Scheim 2019), demographic and socioeconomic variables were used to examine patterns of inequality potentially shaped by intersecting systems of power, rather than as direct measures of these systems.

Ethnicity was derived from school records and categorised as Asian or Asian British; Black, Black British, Caribbean or African; Mixed/Other; and White. Mixed and Other ethnic groups were combined to reduce sparsity. Socioeconomic position was measured using school-recorded free school meal eligibility (FSM; yes/no).

Religion was self-reported through questions on whether participants considered themselves to have a religion and their specific religious affiliation. Responses were categorised as no religion, Islam, and Christianity/Other, with the latter combining Christianity and other religious affiliations to reduce sparsity. Open-text responses were reviewed and recoded where appropriate. Migration status was derived from country of birth (UK-born/non-UK-born).

These dimensions defined a maximum of 96 intersectional strata (2 × 4 × 2 × 3 × 2). Further detail on the composition of the ethnicity and religion categories, including descriptive mental health outcomes by detailed ethnicity, and stratum sizes for both analytic samples, is provided in the Supplementary Material Section 1.

### 2.4. Statistical analysis

Analyses were conducted separately for anxiety and depression (RCADS) and mental wellbeing (SWEMWBS) using complete-case data with participant flow and comparisons between included and excluded participants reported in the Supplementary Material Section 1.

Two-level linear I-MAIHDA models were estimated using maximum likelihood, with individuals (level 1) nested within intersectional strata (level 2) (Evans et al. 2018). Partial pooling (shrinkage) enabled more stable estimation across strata with relatively small sample sizes (Leckie et al. 2025).

For each outcome, two sequential models were estimated. Model 1 (null model) included a random intercept for intersectional strata. The variance partition coefficient (VPC) from this model quantified the proportion of total outcome variance attributable to differences between strata, providing a measure of the discriminatory accuracy of the intersectional classification. Model 2 (additive model) additionally included the five constituent social dimensions as fixed effects, with remaining between-stratum variance representing residual heterogeneity beyond additive associations. The proportional change in variance (PCV) between the null and additive models quantified the proportion of between-stratum variance statistically accounted for by the additive fixed effects (Evans et al. 2018).

Following estimation of Model 2, empirical Bayes predictions of stratum-level random effects were combined with fixed-effects predictions to obtain model-predicted mean outcomes for each stratum. Residual effects represented deviations from outcomes expected under the additive model, identifying strata with higher or lower outcomes than predicted by their constituent social positions (Evans et al. 2018, Moreno-Agostino et al. 2023). Approximate 95% confidence intervals were calculated for predicted means and residual effects (Supplementary Tables S9–S12)

Model assumptions were assessed using residual diagnostics. Sensitivity analyses examined the robustness of findings to differences in analytic sample composition, school-level clustering, adjustment for age and exclusion of migration status from the intersectional strata and additive fixed-effects specification. Additional analyses restricted RCADS observations to the 2024–25 survey wave to assess the influence of differences in questionnaire administration across recruitment periods. Full specifications and results are reported in the Supplementary Material Section 1b.

All multilevel models were estimated using maximum likelihood with the *mixed* command in Stata version 19.5 (StataCorp, College Station, TX, USA).

### 2.5. Qualitative methods

Qualitative workshops were conducted as part of a broader UK study with young people across London, Bradford and Glasgow during summer 2025. Participants were recruited through community partners, who managed registration and provided participant information and consent materials. Participation was voluntary, with no requirement for prior experience of mental health conditions.

Workshops used creative participatory activities, including character journey mapping and prioritisation of social positions and intersections, alongside small- and large-group discussions of mental health inequalities. Sessions were audio-recorded and creative outputs collected. Three reflective interviews were subsequently conducted with participants from the Bradford workshop to develop themes and deepen understanding of their experiences. A workshop plan and reflective interview topic guide are provided in the Supplementary Material Section 3.

Following I-MAIHDA analysis, the qualitative material was revisited through a focused thematic analysis of accounts relevant to the quantitative patterns. Workshop discussions, creative outputs and interviews were analysed using reflexive thematic analysis (Braun et al. 2018) in NVivo 14, with in-depth qualitative findings from all the sites reported elsewhere [redacted for peer review]. For the present study, the qualitative analysis focused on the Bradford workshop and reflective interviews to maintain a shared geographical and social context with the AoW cohort.

Additional qualitative data were generated through a participatory online workshop with young people in Bradford (n=21) to discuss I-MAIHDA findings. The workshop explored how young people understood the five social dimensions used to construct intersectional strata, what these characteristics could and could not tell us about mental health inequalities, and what should be considered when interpreting the observed gender and ethnic patterns. Through facilitated discussion, participants offered possible explanations, questioned emerging interpretations and identified experiences or contextual factors not captured by the quantitative measures. Recordings and field notes were incorporated into the qualitative analysis.

### 2.6. Methodological integration

Mixed-methods integration occurred iteratively across study design, analysis and interpretation (Fetters et al. 2013, Hankivsky and Grace 2015). Initial qualitative findings informed the selection of social dimensions for the quantitative analysis, alongside intersectionality theory and previous evidence. This involved considering the relevance of different dimensions, how they were understood and prioritised by young people, and how they could be represented using available survey measures (Supplementary Section 3). Subsequently, we moved between the I-MAIHDA findings, Bradford qualitative accounts and young people’s interpretations of emerging patterns, using each form of evidence to contextualise, refine and, where appropriate, challenge interpretations developed through the others. Insights from the wider qualitative dataset (from London and Glasgow sites) provided a broader conceptual backdrop and points of comparison but are not explicitly integrated.

Young people’s contributions crossed boundaries between qualitative research and public involvement, which can overlap within participatory approaches (Locock and Boaz 2015, Mc Menamin et al. 2022). Bradford participants contributed experiential accounts and informed the selection of social dimensions and interpretation of quantitative findings. They are referred to as participants throughout. Research questions and qualitative activities were developed with input from a separate national Youth Advisory Panel acting as public advisors. These distinct roles and the dual nature of Bradford participants’ contributions were addressed in the ethical approval and participant information.

### 2.7. Ethics

Ethical approval was obtained from [redacted for peer review] (ref: 23516). Participants provided informed consent for all qualitative data collection occurrences, with opportunities to request adjustments or withdraw. Separate ethical approval was not required for secondary analysis of the AoW data.

## 3. Results

### 3.1. Descriptive statistics

The analytic samples for anxiety and depressive symptoms and mental wellbeing comprised 9,719 and 11,658 participants, respectively (Table S8). The smaller anxiety and depressive symptoms sample reflected differences in questionnaire administration (RCADS was administered only to pupils in Years 8 and 10 after the initial survey wave) and outcome-specific missingness. Participants included in and excluded from the analytic samples differed across several sociodemographic characteristics, including free school meal (FSM) eligibility (Table S4).

The demographic composition of the two samples was similar. Mean age was 13.30 years (SD 1.06; range 12–16) for the anxiety and depressive symptoms sample and 13.25 years (SD 0.96; range 12–16) for the mental wellbeing sample. Mean anxiety and depressive symptom scores were 18.84 (SD 14.25; median 16, IQR 8–27), while mean wellbeing scores were 22.18 (SD 4.47; median 21.54, IQR 19.25–25.03).

Girls reported greater anxiety and depressive symptoms and poorer wellbeing than boys (SMD = 0.67 and −0.43, respectively). Participants eligible for free school meals (FSM) also reported poorer outcomes (SMD = 0.08 and −0.17). Compared with White participants, Asian/Asian British participants reported fewer symptoms (SMD = −0.30) and higher wellbeing (SMD = 0.11), while Black participants reported the highest wellbeing (SMD = 0.31). Muslim participants reported fewer symptoms and better wellbeing than those reporting no religion (SMD = −0.30 and 0.13, respectively). Differences by migration status were small (absolute SMDs ≤0.06).

### 3.2. Model-wide variation and additive main effects

In the null models, between-stratum differences accounted for 13.5% (95% CI 9.6– 18.7%) of variation in anxiety and depressive symptoms and 7.4% (95% CI 4.9– 11.0%) in mental wellbeing (Table 1). Additive main effects accounted for most between-stratum variance (PCV = 93.2% and 94.8%, respectively), leaving residual VPCs of 1.1% and 0.4%, respectively.

**Table 1.** Null and additive i-MAIHDA model estimates for anxiety and depression (RCADS) and mental wellbeing (SWEMWBS)

|  | **RCADS Model 1 (null)** | **RCADS Model 2 (additive)** | **SWEMWBS Model 1 (null)** | **SWEMWBS Model 2 (additive)** |
|---|---|---|---|---|
| **Model-wide estimates and stratum distribution** |  |  |  |  |
| Participants, n | 9,719 | 9,719 | 11,658 | 11,658 |
| Observed intersectional strata, n | 95 | 95 | 96 | 96 |
| Mean participants per stratum | 102.3 | — | 121.4 | — |
| Median participants per stratum | 20 | — | 24 | — |
| Range of stratum sizes | 1–1,514 | — | 1–1,727 | — |
| Strata with fewer than 20 participants, n (%) | 47 (49.5) | — | 44 (45.8) | — |
| Participants in strata with ≥20 observations, n (%) | 9,328 (96.0) | — | 11,283 (96.8) | — |
| **Fixed-effect estimates, B (95% CI)** |  |  |  |  |
| Intercept | 19.57 (18.32, 20.83) | 24.71 (22.95, 26.48) | 22.25 (21.93, 22.56) | 20.97 (20.51, 21.44) |
| Gender |  |  |  |  |
| Female | — | Ref. | — | Ref. |
| Male | — | −9.22 (−10.28, −8.15) | — | 1.98 (1.72, 2.25) |
| Ethnicity |  |  |  |  |
| Asian or Asian British | — | Ref. | — | Ref. |
| Black, Black British, Caribbean or African | — | −1.27 (−3.18, 0.64) | — | 0.82 (0.29, 1.35) |
| Mixed/Other | — | 1.24 (−0.34, 2.81) | — | 0.03 (−0.39, 0.45) |
| White | — | 1.62 (0.03, 3.22) | — | −0.24 (−0.66, 0.19) |
| FSM eligibility |  |  |  |  |
| No | — | Ref. | — | Ref. |
| Yes | — | 1.08 (−0.02, 2.18) | — | −0.73 (−1.00, −0.45) |
| Religion |  |  |  |  |
| No religion | — | Ref. | — | Ref. |
| Islam | — | −3.54 (−5.16, −1.93) | — | 0.80 (0.37, 1.23) |
| Christianity/Other | — | −1.26 (−2.67, 0.16) | — | 0.74 (0.39, 1.10) |
| Migration status |  |  |  |  |
| Born in UK | — | Ref. | — | Ref. |
| Born outside UK | — | −0.45 (−1.59, 0.69) | — | −0.07 (−0.37, 0.22) |
| **Variance components and derived measures** |  |  |  |  |
| Between-stratum variance | 27.43 | 1.87 | 1.50 | 0.079 |
| Individual-level variance | 175.15 | 175.13 | 18.74 | 18.72 |
| VPC (%) | 13.5 | 1.1 | 7.4 | 0.4 |
| PCV (%) | — | 93.2 | — | 94.8 |

**Note:** Two-level linear models with individuals nested within intersectional strata. Model 1 includes a random stratum intercept; Model 2 additionally includes main effects. VPC = variance partition coefficient; PCV = proportional change in between-stratum variance; FSM = free school meal eligibility; CI = confidence interval. Stratum sizes are identical across models. Higher RCADS scores indicate poorer mental health; higher SWEMWBS scores indicate better wellbeing.

Gender showed pronounced associations with both outcomes. Compared with girls, boys reported fewer anxiety and depressive symptoms (B = −9.22, 95% CI −10.28 to −8.15; SMD = −0.65) and higher wellbeing (B = 1.98, 95% CI 1.72–2.25; SMD = 0.44). FSM eligibility was associated with lower wellbeing (B = −0.73, 95% CI −1.00 to −0.45; SMD = −0.16), while the association with anxiety and depressive symptoms was less clear (B = 1.08, 95% CI −0.02 to 2.18).

Compared with Asian/Asian British participants, White participants reported more anxiety and depressive symptoms (B = 1.62, 95% CI 0.03–3.22). Estimates for Black (B = −1.27, 95% CI −3.18 to 0.64) and Mixed/Other participants (B = 1.24, 95% CI −0.34 to 2.81) were compatible with differences in either direction. Black participants had higher estimated wellbeing than Asian/Asian British participants (B = 0.82, 95% CI 0.29–1.35; SMD = 0.18), although they represented a relatively small proportion of the analytic sample. The estimated difference in mental wellbeing between White and Asian/Asian British participants was smaller and uncertain (B = −0.24, 95% CI −0.66 to 0.19), with little evidence of a difference for Mixed/Other participants (B = 0.03, 95% CI −0.39 to 0.45). Descriptive analyses of more detailed ethnicity categories (Supplementary Figures S1 and S2) illustrate variation in mental health outcomes within the broader categories used in the I-MAIHDA analysis.

Compared with participants reporting no religion, Muslim participants reported fewer anxiety and depressive symptoms (B = −3.54, 95% CI −5.16 to −1.93; SMD = −0.25) and higher wellbeing (B = 0.80, 95% CI 0.37–1.23; SMD = 0.18). Participants reporting Christianity/Other also had higher wellbeing (B = 0.74, 95% CI 0.39–1.10; SMD = 0.17), although there was little evidence of a corresponding association with symptoms (B = −1.26, 95% CI −2.67 to 0.16). There was little evidence of associations between migration status and either anxiety and depressive symptoms (B = −0.45, 95% CI −1.59 to 0.69) or wellbeing (B = −0.07, 95% CI −0.37 to 0.22).

### 3.3. Stratum-specific predicted outcomes and residual effects

#### Predicted outcomes across intersectional strata

Figures 2 and 3 present model-predicted outcomes across intersectional strata, ranked from lowest to highest. The examples reported below are restricted to strata containing more than 10 participants to preserve participant confidentiality.

**Figure 2:**
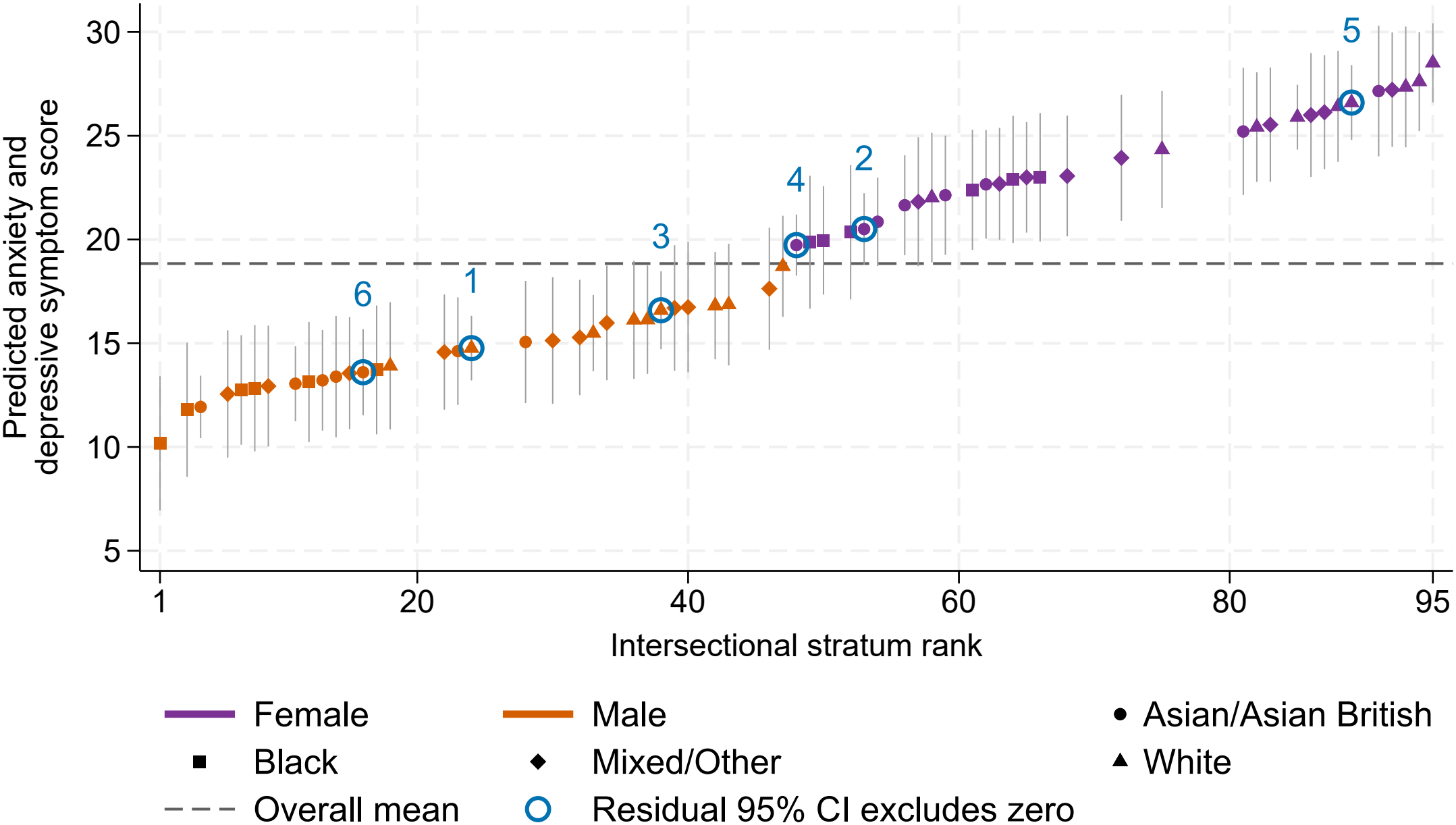
Model-predicted mean anxiety and depressive symptom scores across intersectional strata. Note: Vertical lines indicate 95% CIs; the dashed line indicates the overall sample mean. Blue circles identify strata with residual CIs excluding zero, numbered as in Figure 4.

**Figure 3:**
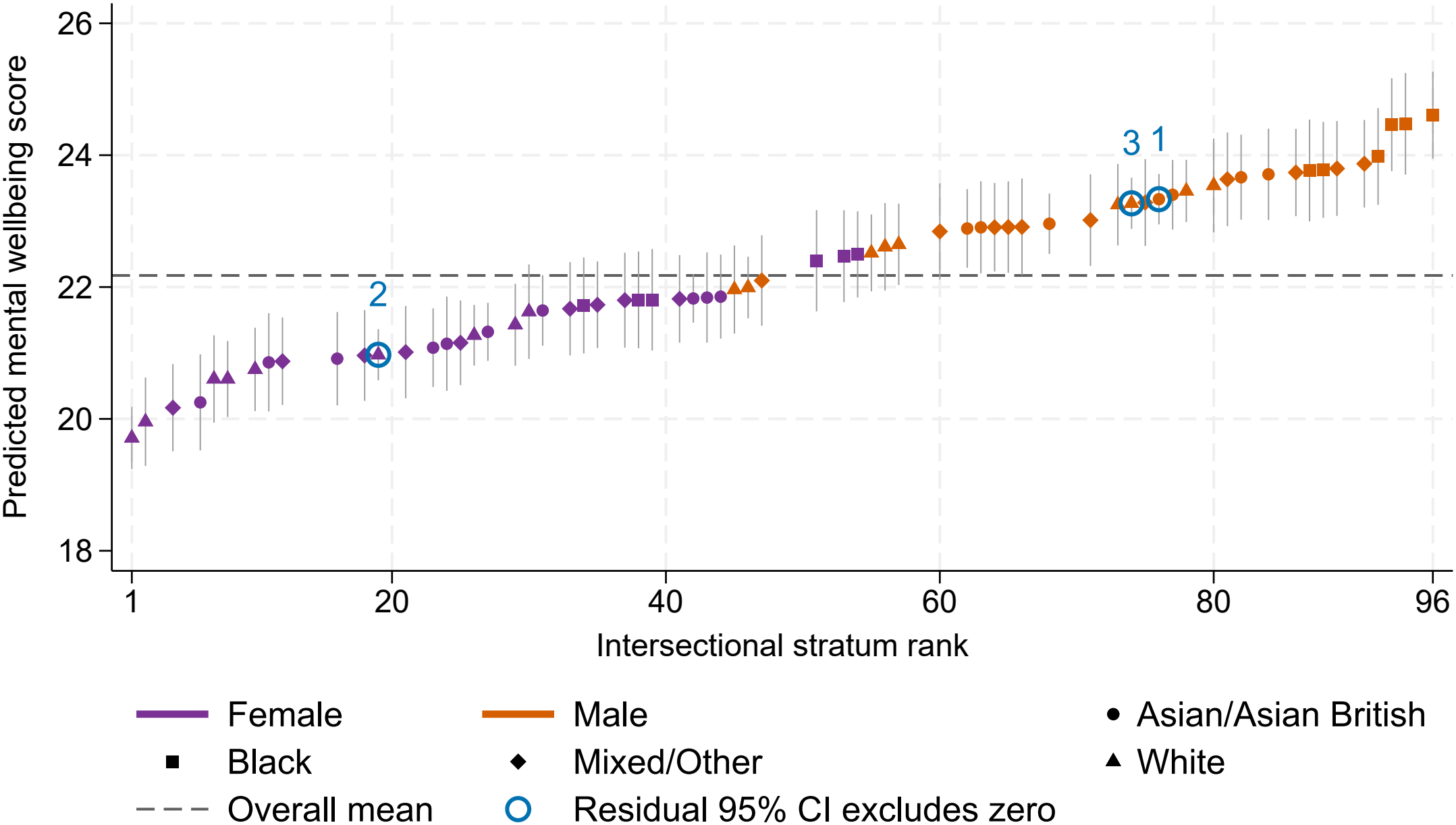
Model-predicted mean mental wellbeing scores across intersectional strata. Note: Vertical lines indicate 95% CIs; the dashed line indicates the overall sample mean. Blue circles identify strata with residual CIs excluding zero, numbered as in Figure 5.

The lowest predicted anxiety and depressive symptom scores were predominantly observed among male strata, including several combinations of Black or Asian/Asian British ethnicity and Muslim religious affiliation. Conversely, the highest predicted scores were concentrated among female strata, particularly those involving White ethnicity and FSM eligibility. For example, the predicted symptom score was 28.51 among White girls eligible for FSM, reporting no religion and born in the UK, compared with 11.93 among Asian/Asian British boys not eligible for FSM, Muslim and born in the UK.

The lowest predicted mental wellbeing scores were predominantly observed among female strata, including White and Mixed/Other ethnic groups. Higher predicted wellbeing scores were concentrated among male strata, with several Black male strata among those with the highest scores. For example, White girls eligible for FSM, reporting no religion and born in the UK had a predicted wellbeing score of 19.71, compared with 24.61 among Black boys not eligible for FSM, reporting Christianity/Other and born outside the UK. The latter stratum contained 97 participants.

These patterns were broadly consistent with the additive main effects, particularly those relating to gender.

#### Residual effects

Figures 4 and 5 present stratum-specific residual effects for anxiety and depressive symptoms and mental wellbeing, respectively, representing deviations from additive expectations (Evans et al. 2024). Positive residuals indicate greater symptoms or better wellbeing than expected, with the reverse applying to negative residuals. The figures identify strata whose 95% confidence intervals excluded zero.

**Figure 4.**
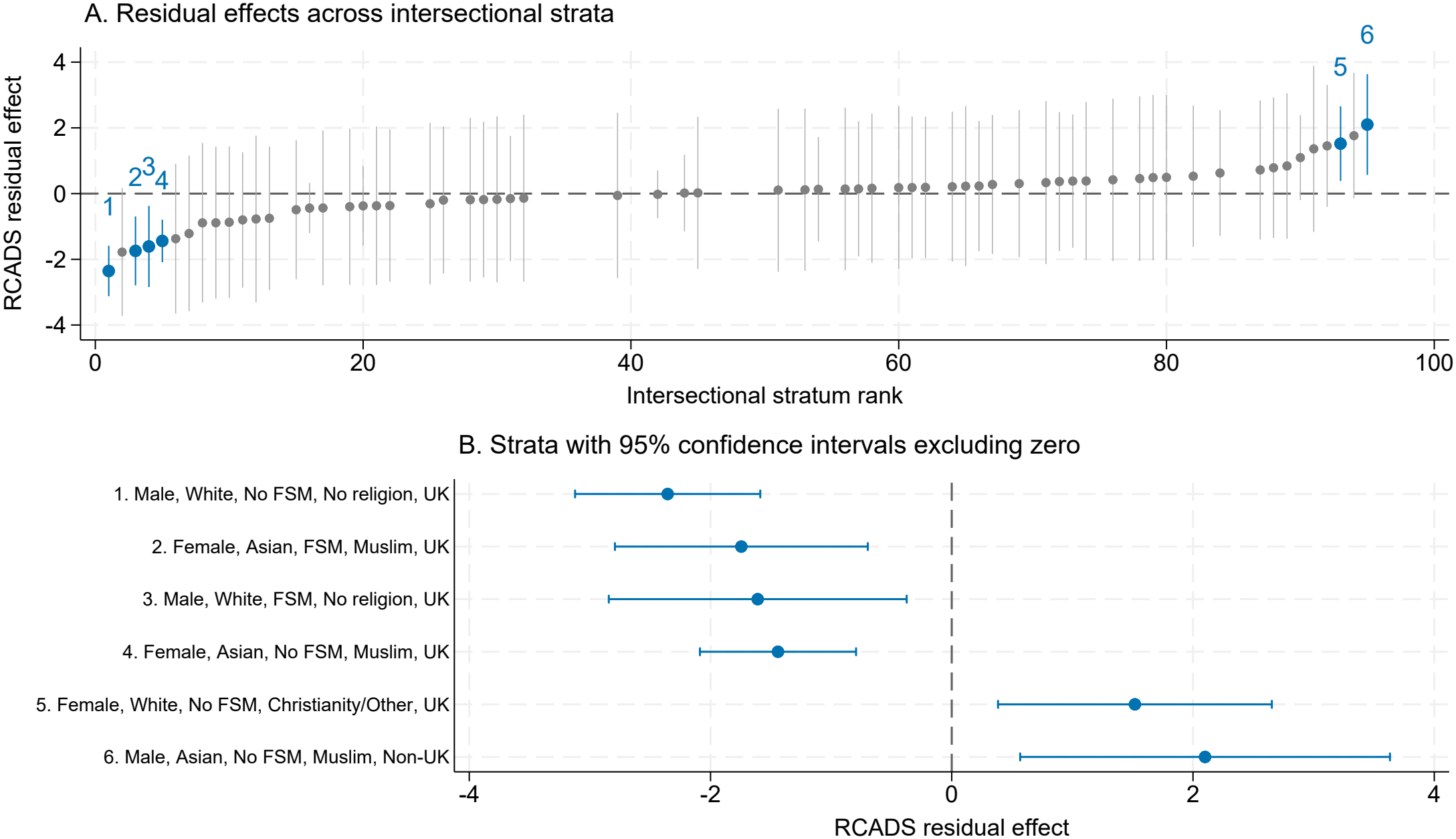
Stratum-specific non-additive residual effects for anxiety and depression symptoms RCADS.

**Figure 5:**
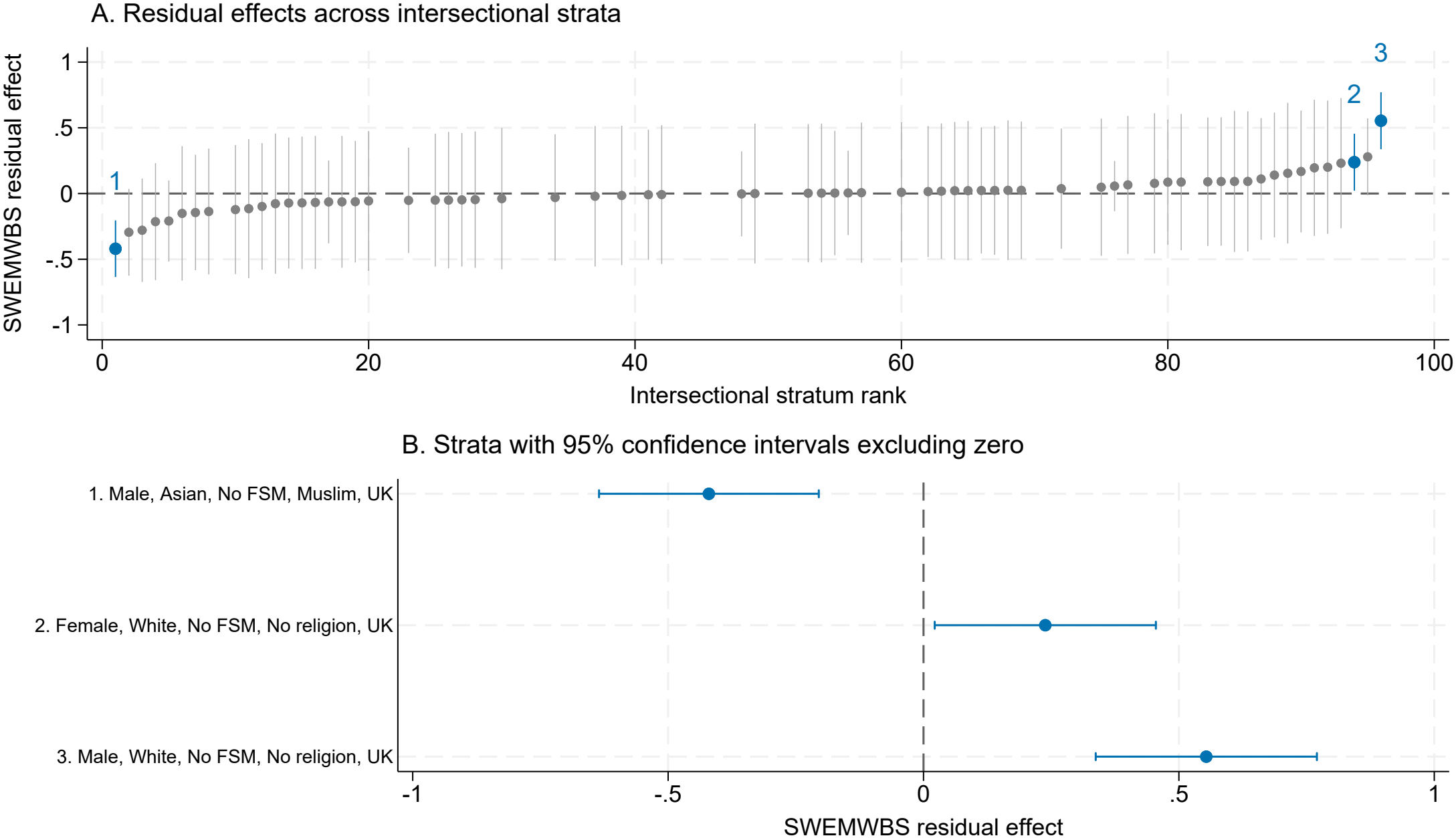
Stratum-specific non-additive residual effects for mental wellbeing. Notes: Residual intersectional stratum effects for RCADS (Figure 4) and SWEMWBS (Figure 5). (A) Ranked residual effects and 95% CIs. (B) Strata with CIs excluding zero, numbered as in Panel A. The dashed line indicates the additive expectation.

Consistent with the high PCV values, most non-additive residual effects were small, with 95% confidence intervals including zero. For anxiety and depressive symptoms, six reportable strata had 95% CIs excluding zero. Four had lower symptom scores than expected under the additive model: White boys not eligible for FSM, reporting no religion and born in the UK (residual effect = −2.35, 95% CI −3.12 to −1.59); Asian/Asian British girls eligible for FSM, Muslim and born in the UK (−1.74, 95% CI −2.79 to −0.70); White boys eligible for FSM, reporting no religion and born in the UK (−1.61, 95% CI −2.84 to −0.37); and Asian/Asian British girls not eligible for FSM, Muslim and born in the UK (−1.44, 95% CI −2.09 to −0.79). Two strata had higher scores than expected: Asian/Asian British boys not eligible for FSM, Muslim and born outside the UK (2.10, 95% CI 0.57 to 3.63), and White girls not eligible for FSM, reporting Christianity/Other religion and born in the UK (1.52, 95% CI 0.38 to 2.65). These positive residuals occurred against markedly different additive predictions (11.51 and 25.08, respectively), resulting in contrasting overall predicted symptom scores (13.61 and 26.60).

For mental wellbeing, three reportable strata had 95% CIs excluding zero. Asian/Asian British boys not eligible for FSM, Muslim and born in the UK had lower wellbeing than expected (residual effect = −0.42, 95% CI −0.64 to −0.20). Despite this negative residual, their predicted wellbeing (23.33) remained above the overall sample mean (22.18). Higher wellbeing than expected was observed among White boys not eligible for FSM, reporting no religion and born in the UK (0.55, 95% CI 0.34 to 0.77), and White girls with the same ethnicity, FSM eligibility, religion and migration status (0.24, 95% CI 0.02 to 0.46). Full stratum-specific estimates are presented in Supplementary Tables S9–S12.

### 3.4. Sensitivity analyses

Findings were robust to differences in analytic sample composition, adjustment for age, exclusion of migration status and restriction of anxiety and depressive symptom data to the 2024–25 survey wave. School-level clustering was limited (intraclass correlation coefficients of 2.0% for anxiety and depressive symptoms and 1.1% for mental wellbeing). Older age was associated with greater symptoms but not wellbeing. Across sensitivity analyses, between-stratum variance, residual VPCs and fixed-effect estimates remained broadly consistent with the primary findings (Supplementary Material, Section 1b).

### 3.5. Integration with qualitative findings

The initial in-person workshops in Bradford involved 22 young people, including 19 girls and three boys, the majority of whom identified as South Asian or Mixed ethnicity (n=19). Three South Asian young women also participated in individual interviews. A subsequent online participatory workshop brought together young people from Bradford (n=21) to reflect on and interpret the quantitative findings, including five individuals who had attended the initial workshops. Although detailed demographic information was not collected for the latter workshop, participants’ contributions drew particularly on experiences of growing up as young women and young people of South Asian heritage.

The qualitative findings are presented together to explore how young people’s experiences informed their interpretations of the quantitative patterns. Where relevant to the analysis, distinctions are made between accounts from the initial workshops and reflections from the subsequent interpretation workshop.

#### 3.5.1. Gendered experiences of mental health inequalities

The quantitative analysis identified pronounced differences in mental health by gender, with girls reporting substantially higher anxiety and depressive symptoms and lower wellbeing than boys. Young people’s accounts contextualised these patterns, highlighting how gendered inequalities were experienced through intersecting cultural, familial and racialised expectations.

This was particularly apparent among South Asian young women, who described tensions between their educational and professional aspirations, ambitions for independence, and culturally situated expectations surrounding domestic responsibilities and marriage:

> “I’m trying to reach my goals, get my education, but then culturally I’m still expected to also fit that homemaker role.”

Participants also described unequal expectations surrounding marriage and family reputation, with daughters subject to greater scrutiny and accountability:

> “It’s like about getting married and it’s not always about aspects and goals. I feel like parents don’t always think like that for their daughter, but [do so] for their son.”

Alongside these experiences, participants identified different expectations placed on young men, particularly around financial responsibility and providing for their families. Reflecting critically on these pressures, one young man described how expectations of leading the family could become entangled with ideals of masculinity and financial status:

> “When they think that they have to be the breadwinner for their family, this builds a lot upon this toxic masculine […] ‘Oh, I make the money. This is how rich I am. Wow, I need to show it off to people’ […] It’s definitely damaging.”

When discussing the quantitative findings in the subsequent participatory workshop, young people from Bradford suggested that gendered expectations could influence how mental health difficulties were recognised and reported. Participants described how boys and young men might feel less comfortable acknowledging emotional difficulties, even in anonymous questionnaires:

> “I think even if it’s anonymous, boys just feel like, I’ll skip that question. It’s not important. Mental health is not important as a boy.”

Others distinguished awareness of mental health from willingness to discuss personal difficulties. As one young man reflected:

> “They know it’s okay, and they know what mental health is, but they still don’t speak about it.”

Participants also questioned whether identical questionnaire items would be interpreted similarly across genders. One young person connected these differences to *“different expectations, responsibilities”* and *“the culture, religious and like the family also come into it”*, highlighting how gendered understandings and expressions of distress may be shaped by intersecting familial, cultural and religious expectations.

#### 3.5.2. Ethnicity, religion and intersecting social inequalities

The quantitative analysis identified lower anxiety and depressive symptoms among Asian/Asian British adolescents than White adolescents, while differences in wellbeing were less evident. Muslim religious affiliation was associated with fewer symptoms and higher wellbeing compared with reporting no religion. Qualitative accounts from Bradford, predominantly reflecting South Asian young people’s experiences, highlighted how ethnic and religious identities were shaped by wider social relations.

Participants described how established South Asian and Muslim communities could foster safety and belonging:

> “I think in Bradford we do have a large South Asian, large Muslim community. So I think there’s a positive sense around the safety aspect for mental health.”

However, young women also described heightened scrutiny surrounding religious identity and its visible expression, with expectations about appearance and behaviour operating both within and outside their communities:

> “Coming from someone who does have Muslim friends who do wear the headscarf but also don’t — you often feel a bit judged and you have to act a certain way or speak a certain way to somewhat fit in.”

Participants also described looking for other women wearing hijabs in unfamiliar environments as an indication of safety. Religious visibility could therefore be associated with both judgement and belonging, illustrating how gendered and racialised experiences intersected.

When presented with the quantitative patterns showing comparatively favourable mental health outcomes among Asian/Asian British adolescents, young people questioned whether these differences necessarily reflected better underlying mental health. Participants suggested that stigma and cultural conceptualisations of mental health could influence how distress was recognised and reported. One young person described how the threshold for acknowledging mental health difficulties might differ:

> “People only want to report it if it’s like really, really severe, like when it gets to a really bad point.”

Others described reluctance to acknowledge distress, including in anonymous questionnaires, because of concerns about disclosure as they felt the schools would still tell their parents. These interpretations resonated with accounts from the initial workshops of mental health difficulties being dismissed or poorly understood within families. One participant reflected:

> “I feel like sometimes I am just a ghost walking around the house as they don’t understand what I am going through.”

Participants also questioned whether limited parental understanding of mental health could be explained by education alone. One young person described knowing parents with professional expertise in mental health who nevertheless dismissed such difficulties:

> “They can be really highly educated […] and still not believing in it. I think it’s […] not always to do with education.”

Others reflected on generational differences in recognising distress, suggesting that older generations’ experiences of hardship and survival could limit what was considered a legitimate mental health concern. These perspectives also shaped young people’s own understandings of mental health and their willingness to acknowledge or disclose distress. Young people described tensions between recognising their own difficulties and respecting parental views that could dismiss or minimise these experiences. They also conveyed how parents and other adults could dismiss or minimise young people’s distress by attributing it to their own behaviour, particularly social media and phone use. Such explanations positioned young people as responsible for their difficulties, potentially undermining the legitimacy of their experiences and discouraging them from acknowledging or disclosing distress. As one participant explained:

> “They might say, oh it’s because you’re always on the phone that you’re going to be affected”

However, participants also recognised that larger families and communities could provide support without necessarily discussing mental health explicitly. As one young person described it:

> “Support, but in an indirect way, so you don’t really realise it.”

These accounts highlighted the potentially contradictory role of family and community relationships, which could provide belonging and support while also shaping expectations about acknowledging distress. They also suggested that age and generational relationships could influence whose experiences were recognised as legitimate. Young people’s interpretations therefore challenged the assumption that comparatively favourable questionnaire scores necessarily indicated better underlying mental health, without establishing whether reporting differences contributed to the quantitative associations.

#### 3.5.3 Beyond the quantitative categories

Young people’s accounts highlighted the limitations of the social characteristics used to construct intersectional strata, particularly in capturing differences within ethnic, religious and migration categories. During the online participatory interpretation workshop, participants were presented with a fictional young person whose characteristics reflected those used in the quantitative analysis. They questioned assumptions made about her identity and circumstances. For example, one participant challenged the assumption that identifying as Muslim necessarily indicated religious observance, explaining that “*we can’t really say if she’s like really religious*”. Another questioned what could be inferred about migration experiences from country of birth alone, suggesting that the young person might belong to “*a multi-generational household where her family may have immigrated over*”. These reflections highlighted within-group heterogeneity, illustrating how shared categorical characteristics could obscure differences in social experiences and circumstances relevant to mental health. This resonates with the low VPCs, which indicated that approximately 90% of individual variation in mental health outcomes occurred within intersectional strata, potentially reflecting differences in experiences not captured by the categorical measures.

Experiences shared during the initial in-person workshops illustrated how migration-related experiences varied within broad categories. One participant who had recently moved to the UK contrasted the positive attention she received because of her accent with the exclusion of other recently arrived young people:

> “But then the girls that came straight from Pakistan or from Afghanistan or somewhere else, nobody came out and talked to them.”

Although country of birth showed little association with mental health in the additive models, these accounts illustrated how experiences of inclusion and exclusion could differ among young people with similar migration characteristics. Further, one Mixed-race participant described being “*from, like, two communities*” but feeling that “*you don’t really fit into either*”, highlighting experiences of belonging that were not adequately represented by the combined Mixed/Other ethnicity category.

Young people also described inequalities associated with living in Bradford, including limited employment opportunities and stigma attached to their geographical identity. Some expressed embarrassment about being from Bradford and described how their accents made their origins recognisable. These experiences reflected classed and regional prejudices that could intersect with racialised stereotypes:

> “There’s this big stereotype around being in Bradford… people know there’s a big South Asian community so they might assume you are from there and you will act and talk a certain way.”

These accounts highlighted socioeconomic and spatial inequalities extending beyond the household circumstances captured by FSM eligibility, which was associated with poorer wellbeing in the quantitative analysis. They also demonstrated how experiences of discrimination, belonging and social expectations varied within categories that appeared relatively homogeneous in the quantitative analysis. The social relations shaping intersectional inequalities could therefore not be fully represented by the characteristics used to construct strata.

## 4. Discussion

This study combined I-MAIHDA with participatory qualitative research to examine intersectional inequalities in adolescent mental health in Bradford, England. Mental health outcomes varied across intersectional strata, with pronounced differences associated with gender and additional associations with socioeconomic position, ethnicity and religious affiliation. Most between-stratum variation was accounted for by additive associations, with relatively modest departures from additive expectations. Young people’s accounts highlighted how these social positions were experienced through interconnected gendered expectations, racialisation, family relationships and experiences of belonging. Together, the findings demonstrate the value of examining both the distribution of mental health inequalities and the social relations through which they are experienced.

The predominance of additive associations is consistent with previous MAIHDA studies of adolescent mental health (Evans and Erickson 2019, Kern et al. 2020, Gustafsson et al. 2025). However, limited statistical departures from additivity should not be interpreted as evidence that the social processes shaping mental health operate independently (Bauer 2014, Evans et al. 2024). Previous analyses of the AoW cohort identified interactions between sex and ethnicity across multiple mental health outcomes, demonstrating that specific associations may differ across social positions even where overall patterns are predominantly additive (Lewer et al. 2026). Our qualitative findings further illustrated how gendered responsibilities, religious expectations and experiences of racialisation were interconnected in young people’s everyday lives. We highlight the importance of distinguishing statistical patterns from the social relations and structural conditions through which inequalities are experienced.

The pronounced gender differences identified in this study are consistent with wider evidence of poorer reported mental health among adolescent girls (Campbell et al. 2021, Taştepe 2025). Research on adolescent gender norms highlights how expectations surrounding behaviour, relationships and responsibilities intersect with socioeconomic, cultural and institutional contexts (Banati et al. 2024). We extend this literature by illustrating how gendered responsibilities and expectations are negotiated within particular familial, cultural and socioeconomic relations, rather than gender operating as an isolated individual characteristic.

Our findings add to evidence of relatively favourable mental health outcomes among adolescents of South Asian heritage in Bradford (Lewer et al. 2026), while highlighting the importance of considering religion alongside ethnicity (Bansal et al. 2022). Evidence that ethnic differences vary by sex further challenges uniform interpretations of these patterns (Lewer et al. 2026). Explanations involving family cohesion, community belonging and religion (Bécares et al. 2012, Stepanous et al. 2025) may overlook the gendered expectations, stigma and dismissal of mental health difficulties that can coexist with community support.

Differences in symptom reporting offer another possible explanation. Measurement invariance research within Age of Wonder identified relatively small differences in RCADS functioning between South Asian and White adolescents (Rai et al., forthcoming). However, psychometric comparability does not necessarily exclude socially patterned differences in recognising and disclosing distress. Moreover, measurement invariance is often assessed across individual social categories, potentially overlooking differences that emerge at their intersections. Recent analysis of the UK Millennium Cohort Study suggests that accounting for intersectional differences in the measurement of psychological distress and wellbeing can reveal inequalities that would otherwise remain undetected (Moreno-Agostino et al. 2026). Our qualitative findings suggest that family and cultural expectations, anticipated disbelief and stigma may shape the threshold at which distress is considered sufficiently serious to report. This highlights the importance of examining how social contexts influence mental health reporting, even where measures function similarly across groups.

Emerging longitudinal evidence suggests that ethnic inequalities in mental health may change across the transition to adulthood. Recent findings from the UK Millennium Cohort Study indicate that the lower prevalence of psychological distress observed among ethnic minority adolescents compared with White adolescents at age 17 was no longer consistently evident at age 23 (Kelly 2026). Further analyses of the same cohort suggest that these patterns may also conceal heterogeneity within broad ethnic categories, particularly among Asian young people, highlighting how aggregation can obscure important inequalities (Moreno-Agostino et al. 2026). This raises questions about how changing social circumstances, responsibilities and experiences of discrimination may shape ethnic inequalities across the life course. Longitudinal intersectional analyses could help establish whether the patterns identified in adolescence persist or change as young people enter adulthood (Holman et al. 2026). Our qualitative findings also highlight age as a relational dimension of inequality, suggesting that intergenerational expectations may shape whose experiences of distress are recognised as legitimate.

Socioeconomic disadvantage remained an important dimension of inequality, with free school meal (FSM) eligibility associated with poorer wellbeing, consistent with previous evidence linking material disadvantage to adolescent mental health (Reiss 2013, Steare et al. 2024). The comparatively favourable outcomes observed among some ethnic and religious groups despite socioeconomic disadvantage suggest that these patterns cannot be understood through a single axis of inequality. Qualitative accounts of employment, financial responsibilities and future independence also highlighted economic pressures extending beyond those captured by FSM eligibility.

Integrating I-MAIHDA with qualitative research offers opportunities to examine how social positions are experienced through interconnected relationships and structural conditions that cannot be captured by quantitative categories alone (Bowleg 2012, Bauer 2014). Importantly, young people’s accounts did not always provide straightforward explanations for the quantitative patterns, particularly where experiences of discrimination and exclusion coexisted with comparatively favourable mental health outcomes. This highlights the value of bringing different forms of evidence into dialogue, rather than expecting qualitative findings to explain or confirm statistical associations (Fetters et al. 2013).

### 4.4. Strengths and limitations

A key strength was the integration of a large, ethnically diverse adolescent cohort with qualitative research conducted within the same geographical and social context. Young people’s involvement in shaping the quantitative analysis and interpreting its findings further strengthened this approach. Methodological challenges and dilemmas are explored in a forthcoming reflection paper.

Several limitations should be acknowledged. I-MAIHDA provides a descriptive framework for examining the distribution of mental health inequalities across social positions and identifying departures from additive expectations; it does not establish the causal processes producing these patterns (Evans et al. 2024). Although findings were robust to age adjustment, the analyses could not establish whether intersectional inequalities change across adolescence. Missing data, differences in questionnaire administration and small numbers within some intersectional strata may also have affected estimates. Although partial pooling improves the stability of stratum-specific estimates, results for smaller strata remain uncertain (Leckie et al. 2025). Differences in questionnaire administration and outcome-specific missingness resulted in partially overlapping analytic samples, which may limit direct comparisons of intersectional patterns across anxiety and depressive symptoms and mental wellbeing.

The operationalisation of the intersectional strata was constrained by available cohort measures. School-recorded binary sex did not capture gender identity or gender diversity, broad ethnic categories obscured heterogeneity within groups, FSM eligibility provided a limited measure of socioeconomic position, and country of birth did not capture the complexity of migration histories or experiences. The models also did not directly measure systems of power such as racism or sexism. Recent methodological developments have emphasised the importance of incorporating measures of intersecting structural inequalities into quantitative intersectionality research (Homan 2019, Zubizarreta and Beccia 2025). Future research could develop structural measures of racism, sexism and socioeconomic inequality in the UK, alongside more comprehensive measures of material disadvantage and discrimination.

The Bradford cohort included a high proportion of adolescents of South Asian heritage, particularly Pakistani heritage, reflecting the city’s demographic composition. This geographical focus enabled a contextually grounded analysis of intersectional inequalities, recognising that experiences of privilege and marginalisation are shaped by local social conditions. However, findings may not be transferable to areas with different social and demographic characteristics. The qualitative workshops were not designed to represent all intersectional strata, and the predominantly Asian composition of the Bradford workshops limited exploration of patterns among Black and Mixed/Other adolescents as well as the most distressed group - White girls who are free school meal eligible. Participants were not necessarily the same individuals included in the quantitative analysis, and their accounts cannot establish the mechanisms underlying population-level associations.

### 4.5. Implications for research, policy and practice

Our findings suggest that responses to adolescent mental health inequalities need to consider how gendered expectations, family relationships, discrimination and material circumstances shape young people’s experiences of distress. The pronounced gender differences highlight the importance of addressing unequal expectations and responsibilities, while the comparatively favourable outcomes among Asian and Muslim adolescents should not obscure experiences of stigma, discrimination or difficulties having distress recognised. Prevention efforts should therefore address structural inequalities while recognising the potentially protective role of family and community relationships (Mental Health Foundation 2020).

Evidence of average differences between social groups may conceal substantial variation in experiences and needs (Bauer 2014, Evans et al. 2024). Policy and practice responses should therefore situate quantitative evidence within its wider social context. Involving people with lived experience in evidence interpretation and intervention design and evaluation may help identify experiences and assumptions that quantitative measures overlook. Translating intersectionality into policy and practice nevertheless remains challenging (Holman et al. 2021, The Scottish Government 2022, Hull et al. 2023).

### 4.6. Conclusion

This study demonstrates the value of combining I-MAIHDA with participatory qualitative research to examine adolescent mental health inequalities across intersecting social positions. Although most between-stratum variation was accounted for by additive associations, young people’s accounts illustrated how these positions were experienced through interconnected social relations and structural conditions. Integrating population-level patterns with young people’s perspectives provides a more comprehensive understanding of mental health inequalities, highlighting the importance of examining both their distribution and the processes through which they are produced.

## Data Availability

All data within the article are accessible via the expression of interest process to Born in Bradford (Age of Wonder). The authors do not have permission to share the data, but can share syntax and coding processes.

https://borninbradford.nhs.uk/

