## Supplementary materials for "Inequalities in mental health among adolescents in the North of England: A mixed methods and intersectional approach using I-MAIHDA"

**Supplementary Section 1: Additional quantitative methods information**

**Table S1: Participant flow table**

| **Stage** | **RCADS N** | **SWEMWBS N** |
| --- | --- | --- |
| Records in cleaned dataset | 23,204 | 23,204 |
| Questionnaire-eligible records | 16,588 | 23,204* |
| One observation per participant | 14,415 | 16,549 |
| Outcome observed at selected observation | 11,552 | 13,745 |
| Final complete-case analytic sample† | 9,719 | 11,658 |

**RCADS questionnaire eligibility followed the administration protocol: all year groups in 2022–23 and Years 8 and 10 from 2023–24 onwards. SWEMWBS was administered to all year groups in all sessions. †For each outcome, one deterministic earliest eligible survey observation was selected per participant before restricting to observed outcome and complete intersectional-variable data. The final analytic samples required observed outcome data and complete data for gender, ethnicity, free school meal eligibility, religion and migration status.*

**Ethnicity and religion variables**

**Figure S1. Mean anxiety and depressive symptom scores by detailed school-reported ethnicity**

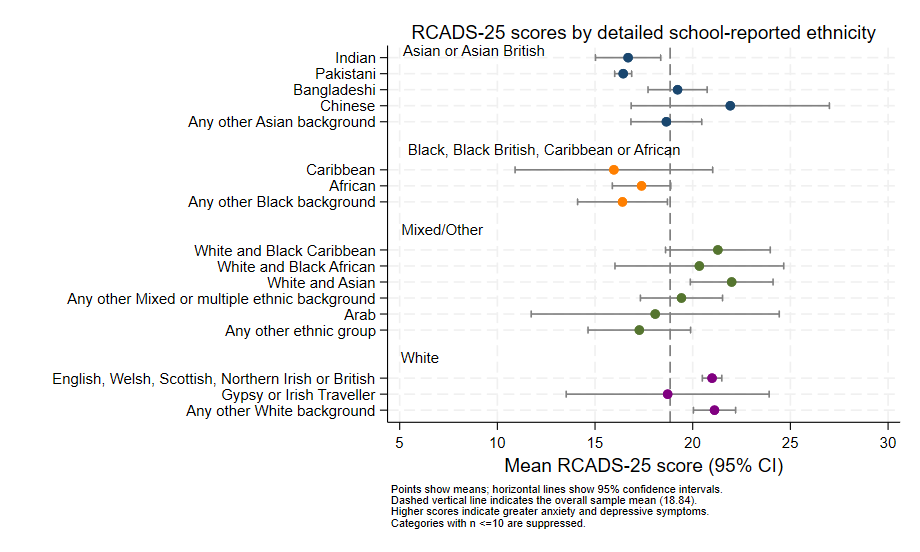
Points represent mean anxiety and depressive symptom scores (RCADS-25), and horizontal lines represent 95% confidence intervals. Detailed ethnicities are grouped according to the four higher-level school-reported ethnicity categories used in the primary I-MAIHDA analysis. Higher scores indicate greater anxiety and depressive symptoms. Categories containing ≤10 participants are suppressed in accordance with disclosure requirements. Estimates are descriptive and unadjusted for other sociodemographic characteristics.

**Figure S2. Mean mental wellbeing scores by detailed school-reported ethnicity**

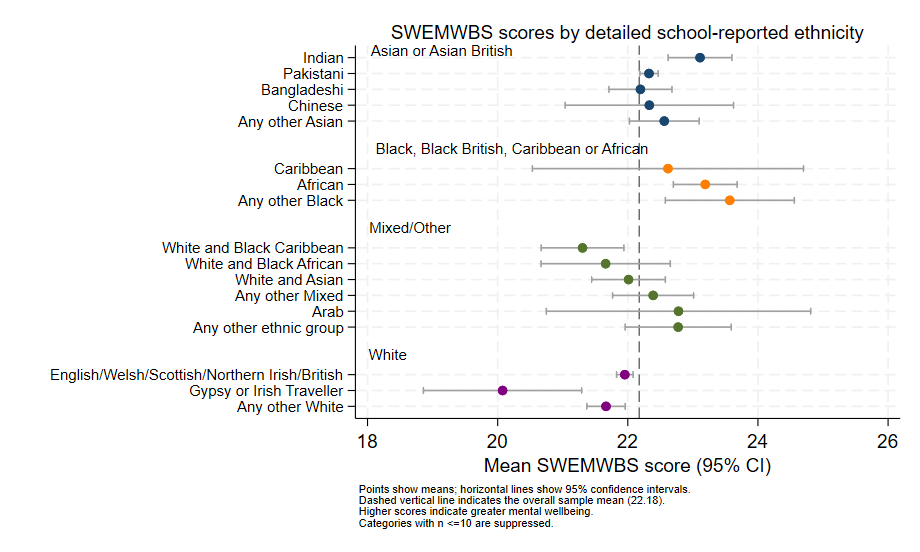

Points represent mean mental wellbeing scores (SWEMWBS), and horizontal lines represent 95% confidence intervals. Detailed ethnicities are grouped according to the four higher-level school-reported ethnicity categories used in the primary I-MAIHDA analysis. Higher scores indicate better mental wellbeing. Categories containing ≤10 participants are suppressed in accordance with disclosure requirements. Estimates are descriptive and unadjusted for other sociodemographic characteristics.

**Supplementary Table S2. Composition of religious affiliation categories used in the intersectional analyses**

| **Analytical category** | **Detailed religious affiliation** | RCADS n (%) | SWEMWBS n (%) |
| --- | --- | --- | --- |
| No religion | No religion, including recoded responses | 3,229 (33.2) | 4,040 (34.7) |
| Islam | Islam, including recoded responses | 4,608 (47.4) | 5,287 (45.4) |
| Christianity/Other | Christianity | 1,611 (16.6) | 2,015 (17.3) |
|  | Buddhism | 15 (0.2) | 15 (0.1) |
|  | Hinduism | 67 (0.7) | 72 (0.6) |
|  | Sikhism | 90 (0.9) | 100 (0.9) |
|  | Judaism and other specified religions | 99 (1.0) | 129 (1.1) |
| Total |  | 9,719 (100.0) | 11,658 (100.0) |

Note: Religious affiliation was derived from survey questions on religious identification and specific affiliation, including recoded open-text responses. Judaism was combined with other specified religions to protect small cell counts. All frequencies refer to the final outcome-specific analytic samples.

Supplementary Table S2 presents the detailed religious affiliations contributing to the three categories used in the intersectional analyses. Christianity accounted for the majority of participants within the Christianity/Other category, which also included Buddhism, Hinduism, Sikhism, Judaism and other specified religions. This grouping was necessary to reduce sparsity across intersectional strata but combines distinct religious affiliations and may obscure differences in young people's experiences and mental health.

**Supplementary Section 1a: Missing data**

Missingness was assessed separately for each outcome before complete-case restrictions were applied. For RCADS, 16,588 survey records met the questionnaire administration protocol, representing 14,415 unique participants after retaining the earliest eligible observation per participant. RCADS scores were observed for 11,552 participants (80.1%). For SWEMWBS, 16,549 participants remained after retaining the earliest observation per participant, of whom 13,745 (83.1%) had an observed wellbeing score. Missingness in the stratum-defining variables was low for gender and FSM eligibility but higher for ethnicity, religion and migration status (Table S3). Missingness overlapped across variables, as some participants had missing data on multiple variables. To assess potential selection into the complete-case analyses, characteristics of participants included in each final analytic sample were compared descriptively with those excluded because of missing outcome and/or stratum-defining data (Table S4).

**Table S3. Missingness in outcome-specific one-observation samples**

| **Variable** | **RCADS missing, n (%)¹** | **SWEMWBS missing, n (%)²** |
| --- | --- | --- |
| Outcome | 2,863 (19.9) | 2,804 (16.9) |
| Gender | 1 (<0.1) | 1 (<0.1) |
| Ethnicity | 744 (5.2) | 769 (4.6) |
| FSM eligibility | 93 (0.6) | 93 (0.6) |
| Religion | 1,133 (7.9) | 1,262 (7.6) |
| Migration status | 1,459 (10.1) | 1,639 (9.9) |
| Age | 5 (<0.1) | 6 (<0.1) |

*¹ RCADS n=14,415.*
 *² SWEMWBS n=16,549.*

Missingness in the strata variables was generally low for gender and free school meal eligibility but higher for ethnicity, religion and migration status in both outcome samples.

**Table S4. Participant characteristics according to inclusion in the outcome-specific analytic samples**

| **Characteristic** | **Category** | **RCADS included (n=9,719) n (%)** | **RCADS excluded (n=4,696) n (%)** | **RCADS excluded non-missing %** | **SWEMWBS included (n=11,658) n (%)** | **SWEMWBS excluded (n=4,891) n (%)** | **SWEMWBS excluded non-missing %** |
| --- | --- | --- | --- | --- | --- | --- | --- |
| Gender | Female | 5,113 (52.6) | 2,558 (54.5) | 54.5 | 6,137 (52.6) | 2,553 (52.2) | 52.2 |
|  | Male | 4,606 (47.4) | 2,137 (45.5) | 45.5 | 5,521 (47.4) | 2,337 (47.8) | 47.8 |
|  | Missing | 0 (0.0) | 1 (<0.1) | — | 0 (0.0) | 1 (<0.1) | — |
| Ethnicity | Asian or Asian British | 4,466 (46.0) | 2,279 (48.5) | 57.7 | 5,110 (43.8) | 2,450 (50.1) | 59.4 |
|  | Black, Black British, Caribbean or African | 424 (4.4) | 132 (2.8) | 3.3 | 509 (4.4) | 161 (3.3) | 3.9 |
|  | Mixed/Other | 683 (7.0) | 295 (6.3) | 7.5 | 842 (7.2) | 334 (6.8) | 8.1 |
|  | White | 4,146 (42.7) | 1,246 (26.5) | 31.5 | 5,197 (44.6) | 1,177 (24.1) | 28.6 |
|  | Missing | 0 (0.0) | 744 (15.8) | — | 0 (0.0) | 769 (15.7) | — |
| FSM eligibility | No | 7,147 (73.5) | 3,121 (66.5) | 67.8 | 8,450 (72.5) | 3,220 (65.8) | 67.1 |
|  | Yes | 2,572 (26.5) | 1,482 (31.6) | 32.2 | 3,208 (27.5) | 1,578 (32.3) | 32.9 |
|  | Missing | 0 (0.0) | 93 (2.0) | — | 0 (0.0) | 93 (1.9) | — |
| Religion | No religion | 3,229 (33.2) | 848 (18.1) | 23.8 | 4,040 (34.7) | 755 (15.4) | 20.8 |
|  | Islam | 4,608 (47.4) | 2,239 (47.7) | 62.8 | 5,287 (45.4) | 2,359 (48.2) | 65.0 |
|  | Christianity/Other | 1,882 (19.4) | 476 (10.1) | 13.4 | 2,331 (20.0) | 515 (10.5) | 14.2 |
|  | Missing | 0 (0.0) | 1,133 (24.1) | — | 0 (0.0) | 1,262 (25.8) | — |
| Migration status | Born in UK | 8,303 (85.4) | 2,638 (56.2) | 81.5 | 9,950 (85.4) | 2,617 (53.5) | 80.5 |
|  | Born outside UK | 1,416 (14.6) | 599 (12.8) | 18.5 | 1,708 (14.7) | 635 (13.0) | 19.5 |
|  | Missing | 0 (0.0) | 1,459 (31.1) | — | 0 (0.0) | 1,639 (33.5) | — |
| Age | Mean (SD) | 13.30 (1.06) | 13.28 (1.04) | — | 13.25 (0.96) | 13.34 (0.99) | — |

**Note.** Values are n (%) unless otherwise stated. Percentages are calculated using the total number of participants in each inclusion group. Non-missing percentages are calculated using the number of participants with observed data for each characteristic, excluding missing observations. Non-missing percentages are presented only for excluded participants, as included participants had complete data for all categorical characteristics. Percentages may not sum to 100% due to rounding. FSM = free school meal eligibility; SD = standard deviation.

Included and excluded participants were similar in age and gender distribution for both outcomes. Among participants with observed data for each characteristic, excluded participants were more likely to be Asian/Asian British, Muslim, eligible for FSM and born outside the UK. Differences were particularly pronounced for ethnicity and religion. However, these comparisons should be interpreted in the context of substantial missingness in ethnicity, religion and migration status among excluded participants.

**Supplementary material Section 1b: Sensitivity analyses**

We conducted a series of sensitivity analyses to assess the robustness of findings to decisions concerning potential school-level clustering, adjustment for age, inclusion of migration status in the intersectional strata, differences in RCADS administration across recruitment periods, selection of observations among participants with repeated surveys, and heteroscedasticity. Results were generally robust across alternative specifications, as detailed below.

**Common analytic sample**

To assess whether differences in analytic samples influenced the findings, we repeated both sets of I-MAIHDA models using a common sample of 9,377 participants with complete data for both outcomes and all five intersectional variables. This sample represented 96.5% of the primary anxiety and depressive symptoms sample and included 95 intersectional strata. Fixed-effect estimates were broadly consistent with the primary analyses. The proportion of between-stratum variance explained by additive main effects remained high for both anxiety and depressive symptoms (92.8% compared with 93.2% in the primary analysis) and mental wellbeing (95.6% compared with 94.8%). Residual VPCs also remained low, indicating that the main findings were robust to restricting both outcomes to the same participants (Table S5).

**Table S5: Common sample size comparison**

| **Outcome** | **N** | **Strata** | **Null VPC (%)** | **Residual VPC (%)** | **PCV (%)** |
| --- | --- | --- | --- | --- | --- |
| **RCADS – primary** | 9,719 | 95 | 13.5 | 1.1 | 93.2 |
| **RCADS – common sample** | 9,377 | 95 | 13.3 | 1.0 | 92.8 |
| **SWEMWBS – primary** | 11,658 | 96 | 7.4 | 0.4 | 94.8 |
| **SWEMWBS – common sample** | 9,377 | 95 | 7.4 | 0.4 | 95.6 |

**School clustering**

As participants were recruited from 27 schools, we conducted sensitivity analyses to assess clustering of outcomes at the school level. Random-intercept models indicated relatively little between-school variation. For anxiety and depression symptoms (N=9,719), the school-level Intraclass Correlation Coefficient (ICC) was 0.020 (95% CI 0.011–0.038) in the null model and 0.012 (95% CI 0.006–0.026) after adjustment for gender, ethnicity, free school meal eligibility, religion and migration status. For mental wellbeing (N=11,658), the corresponding ICCs were 0.011 (95% CI 0.006–0.021) and 0.010 (95% CI 0.005–0.019), respectively. Thus, only a small proportion of outcome variation was attributable to differences between schools, providing little indication that school-level clustering materially influenced the primary findings.

**Age as a fixed effect**

Age was included as an additional fixed effect to assess whether differences in participant age influenced the estimated associations and between-stratum variation. Older age was associated with higher anxiety and depressive symptom scores (B = 0.68, 95% CI 0.42 to 0.95). However, inclusion of age had negligible influence on residual between-stratum variation: the between-stratum variance changed from 1.87 in the primary additive model to 1.84, and the residual VPC from 0.0106 to 0.0104. Fixed-effect estimates for the constituent social positions were also very similar to those in the primary model. Age was not associated with mental wellbeing (B = 0.01, 95% CI −0.08 to 0.09), and both the between-stratum variance (0.079) and residual VPC (0.0042) were essentially unchanged. Adjustment for age therefore did not materially alter the substantive conclusions.

**Excluding migration status**

Migration status was retained as an intersectional stratum dimension in the primary specification because of its theoretical relevance to the social patterning of young people's mental health. As a sensitivity analysis, models for both outcomes were re-estimated after removing migration status from the intersectional stratum definition and additive main-effects specification, reducing the number of observed strata from 95 to 48 for anxiety and depression symptoms and from 96 to 48 for mental wellbeing.

For RCADS, the null-model VPC was similar to the primary estimate (0.140 versus 0.135). Following adjustment for the remaining social positions, the residual VPC was somewhat lower than in the primary model (0.0065 versus 0.0106), and the PCV was higher (96.0% versus 93.2%). For SWEMWBS, the null-model VPC increased modestly (0.088 versus 0.074), while the residual VPC remained low (0.0052 versus 0.0042) and the PCV was similar (94.5% versus 94.8%). Fixed-effect estimates remained broadly similar in direction and magnitude for both outcomes. Overall, the finding that most between-stratum variation was accounted for by additive associations with the constituent social positions was robust to excluding migration status from the intersectional specification.

**Restricting RCADS analysis to 2024-25**

In the primary analysis, participants were included across recruitment periods, with one observation retained per participant. RCADS administration differed across these periods: it was administered to all year groups in 2022–23, but only to Years 8 and 10 from 2023–24 onwards. For participants with repeated survey observations, the earliest RCADS-eligible observation was selected before restricting to those with an observed outcome and complete data on the intersectional variables. To assess whether combining observations collected under different RCADS administration protocols influenced the findings, we repeated the analysis using only data collected in the 2024–25 academic year, when RCADS was administered consistently to Years 8 and 10.

This resulted in an analytic sample of 4,610 participants across 86 observed intersectional strata. The null-model VPC was very similar to the primary estimate (0.133 versus 0.135), indicating a comparable degree of between-stratum variation. Following adjustment for the constituent social positions, the residual VPC was also similar (0.0127 versus 0.0106), while the proportional change in between-stratum variance was slightly lower than in the primary analysis (91.6% versus 93.2%). Fixed-effect estimates were broadly comparable in direction and magnitude, although estimates were less precise in the smaller single-period sample. Restricting the analysis to 2024–25 therefore produced the same overall pattern of substantial between-stratum variation in the null model and marked attenuation following adjustment for the constituent social positions.

**Supplementary material Section 1c: intersectional strata**

**Table S6. Numbers of participants in each theoretically possible intersectional stratum in the RCADS and SWEMWBS analytic samples**

| **Strata ID** | **Stratum description** | **N RCADS** | **N SWEMWBS** |
| --- | --- | --- | --- |
| 1 | Female \| Asian or Asian British \| No FSM \| No religion \| Born in UK | 14 | 16 |
| 2 | Female \| Asian or Asian British \| No FSM \| No religion \| Born outside UK | ≤10 | 11 |
| 3 | Female \| Asian or Asian British \| No FSM \| Islam \| Born in UK | 1,514 | 1,727 |
| 4 | Female \| Asian or Asian British \| No FSM \| Islam \| Born outside UK | 173 | 209 |
| 5 | Female \| Asian or Asian British \| No FSM \| Christianity/Other \| Born in UK | 65 | 81 |
| 6 | Female \| Asian or Asian British \| No FSM \| Christianity/Other \| Born outside UK | 33 | 42 |
| 7 | Female \| Asian or Asian British \| FSM \| No religion \| Born in UK | 12 | 15 |
| 8 | Female \| Asian or Asian British \| FSM \| No religion \| Born outside UK | ≤10 | ≤10 |
| 9 | Female \| Asian or Asian British \| FSM \| Islam \| Born in UK | 519 | 601 |
| 10 | Female \| Asian or Asian British \| FSM \| Islam \| Born outside UK | 92 | 98 |
| 11 | Female \| Asian or Asian British \| FSM \| Christianity/Other \| Born in UK | ≤10 | 13 |
| 12 | Female \| Asian or Asian British \| FSM \| Christianity/Other \| Born outside UK | ≤10 | ≤10 |
| 13 | Female \| Black, Black British, Caribbean or African \| No FSM \| No religion \| Born in UK | ≤10 | ≤10 |
| 14 | Female \| Black, Black British, Caribbean or African \| No FSM \| No religion \| Born outside UK | ≤10 | ≤10 |
| 15 | Female \| Black, Black British, Caribbean or African \| No FSM \| Islam \| Born in UK | ≤10 | ≤10 |
| 16 | Female \| Black, Black British, Caribbean or African \| No FSM \| Islam \| Born outside UK | 17 | 19 |
| 17 | Female \| Black, Black British, Caribbean or African \| No FSM \| Christianity/Other \| Born in UK | 36 | 48 |
| 18 | Female \| Black, Black British, Caribbean or African \| No FSM \| Christianity/Other \| Born outside UK | 85 | 106 |
| 19 | Female \| Black, Black British, Caribbean or African \| FSM \| No religion \| Born in UK | ≤10 | ≤10 |
| 20 | Female \| Black, Black British, Caribbean or African \| FSM \| No religion \| Born outside UK | ≤10 | ≤10 |
| 21 | Female \| Black, Black British, Caribbean or African \| FSM \| Islam \| Born in UK | ≤10 | ≤10 |
| 22 | Female \| Black, Black British, Caribbean or African \| FSM \| Islam \| Born outside UK | 12 | 18 |
| 23 | Female \| Black, Black British, Caribbean or African \| FSM \| Christianity/Other \| Born in UK | 22 | 22 |
| 24 | Female \| Black, Black British, Caribbean or African \| FSM \| Christianity/Other \| Born outside UK | 17 | 20 |
| 25 | Female \| Mixed/Other \| No FSM \| No religion \| Born in UK | 51 | 61 |
| 26 | Female \| Mixed/Other \| No FSM \| No religion \| Born outside UK | ≤10 | ≤10 |
| 27 | Female \| Mixed/Other \| No FSM \| Islam \| Born in UK | 57 | 61 |
| 28 | Female \| Mixed/Other \| No FSM \| Islam \| Born outside UK | 11 | 15 |
| 29 | Female \| Mixed/Other \| No FSM \| Christianity/Other \| Born in UK | 44 | 55 |
| 30 | Female \| Mixed/Other \| No FSM \| Christianity/Other \| Born outside UK | 18 | 21 |
| 31 | Female \| Mixed/Other \| FSM \| No religion \| Born in UK | 52 | 72 |
| 32 | Female \| Mixed/Other \| FSM \| No religion \| Born outside UK | ≤10 | ≤10 |
| 33 | Female \| Mixed/Other \| FSM \| Islam \| Born in UK | 57 | 78 |
| 34 | Female \| Mixed/Other \| FSM \| Islam \| Born outside UK | 32 | 33 |
| 35 | Female \| Mixed/Other \| FSM \| Christianity/Other \| Born in UK | 20 | 29 |
| 36 | Female \| Mixed/Other \| FSM \| Christianity/Other \| Born outside UK | ≤10 | ≤10 |
| 37 | Female \| White \| No FSM \| No religion \| Born in UK | 1,054 | 1,296 |
| 38 | Female \| White \| No FSM \| No religion \| Born outside UK | 52 | 63 |
| 39 | Female \| White \| No FSM \| Islam \| Born in UK | 11 | 12 |
| 40 | Female \| White \| No FSM \| Islam \| Born outside UK | ≤10 | ≤10 |
| 41 | Female \| White \| No FSM \| Christianity/Other \| Born in UK | 429 | 518 |
| 42 | Female \| White \| No FSM \| Christianity/Other \| Born outside UK | 54 | 75 |
| 43 | Female \| White \| FSM \| No religion \| Born in UK | 310 | 422 |
| 44 | Female \| White \| FSM \| No religion \| Born outside UK | 23 | 25 |
| 45 | Female \| White \| FSM \| Islam \| Born in UK | ≤10 | ≤10 |
| 46 | Female \| White \| FSM \| Islam \| Born outside UK | ≤10 | ≤10 |
| 47 | Female \| White \| FSM \| Christianity/Other \| Born in UK | 102 | 135 |
| 48 | Female \| White \| FSM \| Christianity/Other \| Born outside UK | 36 | 45 |
| 49 | Male \| Asian or Asian British \| No FSM \| No religion \| Born in UK | 28 | 29 |
| 50 | Male \| Asian or Asian British \| No FSM \| No religion \| Born outside UK | ≤10 | ≤10 |
| 51 | Male \| Asian or Asian British \| No FSM \| Islam \| Born in UK | 1,185 | 1,316 |
| 52 | Male \| Asian or Asian British \| No FSM \| Islam \| Born outside UK | 193 | 228 |
| 53 | Male \| Asian or Asian British \| No FSM \| Christianity/Other \| Born in UK | 70 | 73 |
| 54 | Male \| Asian or Asian British \| No FSM \| Christianity/Other \| Born outside UK | 26 | 30 |
| 55 | Male \| Asian or Asian British \| FSM \| No religion \| Born in UK | ≤10 | ≤10 |
| 56 | Male \| Asian or Asian British \| FSM \| No religion \| Born outside UK | ≤10 | ≤10 |
| 57 | Male \| Asian or Asian British \| FSM \| Islam \| Born in UK | 401 | 486 |
| 58 | Male \| Asian or Asian British \| FSM \| Islam \| Born outside UK | 91 | 99 |
| 59 | Male \| Asian or Asian British \| FSM \| Christianity/Other \| Born in UK | ≤10 | ≤10 |
| 60 | Male \| Asian or Asian British \| FSM \| Christianity/Other \| Born outside UK | ≤10 | ≤10 |
| 61 | Male \| Black, Black British, Caribbean or African \| No FSM \| No religion \| Born in UK | ≤10 | ≤10 |
| 62 | Male \| Black, Black British, Caribbean or African \| No FSM \| No religion \| Born outside UK | ≤10 | ≤10 |
| 63 | Male \| Black, Black British, Caribbean or African \| No FSM \| Islam \| Born in UK | ≤10 | ≤10 |
| 64 | Male \| Black, Black British, Caribbean or African \| No FSM \| Islam \| Born outside UK | 13 | 14 |
| 65 | Male \| Black, Black British, Caribbean or African \| No FSM \| Christianity/Other \| Born in UK | 37 | 43 |
| 66 | Male \| Black, Black British, Caribbean or African \| No FSM \| Christianity/Other \| Born outside UK | 78 | 97 |
| 67 | Male \| Black, Black British, Caribbean or African \| FSM \| No religion \| Born in UK | ≤10 | ≤10 |
| 68 | Male \| Black, Black British, Caribbean or African \| FSM \| No religion \| Born outside UK | ≤10 | ≤10 |
| 69 | Male \| Black, Black British, Caribbean or African \| FSM \| Islam \| Born in UK | ≤10 | ≤10 |
| 70 | Male \| Black, Black British, Caribbean or African \| FSM \| Islam \| Born outside UK | 13 | 16 |
| 71 | Male \| Black, Black British, Caribbean or African \| FSM \| Christianity/Other \| Born in UK | 27 | 30 |
| 72 | Male \| Black, Black British, Caribbean or African \| FSM \| Christianity/Other \| Born outside UK | 17 | 23 |
| 73 | Male \| Mixed/Other \| No FSM \| No religion \| Born in UK | 48 | 52 |
| 74 | Male \| Mixed/Other \| No FSM \| No religion \| Born outside UK | 14 | 15 |
| 75 | Male \| Mixed/Other \| No FSM \| Islam \| Born in UK | 57 | 64 |
| 76 | Male \| Mixed/Other \| No FSM \| Islam \| Born outside UK | 15 | 15 |
| 77 | Male \| Mixed/Other \| No FSM \| Christianity/Other \| Born in UK | 41 | 52 |
| 78 | Male \| Mixed/Other \| No FSM \| Christianity/Other \| Born outside UK | 16 | 18 |
| 79 | Male \| Mixed/Other \| FSM \| No religion \| Born in UK | 27 | 37 |
| 80 | Male \| Mixed/Other \| FSM \| No religion \| Born outside UK | ≤10 | ≤10 |
| 81 | Male \| Mixed/Other \| FSM \| Islam \| Born in UK | 41 | 55 |
| 82 | Male \| Mixed/Other \| FSM \| Islam \| Born outside UK | 32 | 43 |
| 83 | Male \| Mixed/Other \| FSM \| Christianity/Other \| Born in UK | 17 | 25 |
| 84 | Male \| Mixed/Other \| FSM \| Christianity/Other \| Born outside UK | ≤10 | 15 |
| 85 | Male \| White \| No FSM \| No religion \| Born in UK | 1,048 | 1,296 |
| 86 | Male \| White \| No FSM \| No religion \| Born outside UK | 66 | 83 |
| 87 | Male \| White \| No FSM \| Islam \| Born in UK | 16 | 17 |
| 88 | Male \| White \| No FSM \| Islam \| Born outside UK | ≤10 | ≤10 |
| 89 | Male \| White \| No FSM \| Christianity/Other \| Born in UK | 371 | 450 |
| 90 | Male \| White \| No FSM \| Christianity/Other \| Born outside UK | 57 | 76 |
| 91 | Male \| White \| FSM \| No religion \| Born in UK | 348 | 461 |
| 92 | Male \| White \| FSM \| No religion \| Born outside UK | 21 | 26 |
| 93 | Male \| White \| FSM \| Islam \| Born in UK | ≤10 | ≤10 |
| 94 | Male \| White \| FSM \| Islam \| Born outside UK | ≤10 | ≤10 |
| 95 | Male \| White \| FSM \| Christianity/Other \| Born in UK | 91 | 125 |
| 96 | Male \| White \| FSM \| Christianity/Other \| Born outside UK | 32 | 41 |
| **Total** |  | **9,719** | **11,658** |

**Note.** RCADS N = 9,719; SWEMWBS N = 11,658. Counts are based on outcome-specific complete-case analytic samples with one observation per participant. The table includes all 96 theoretically possible intersectional strata defined by gender, ethnicity, free school meal eligibility (FSM), religion and migration status. One theoretically possible stratum was unobserved in the RCADS analytic sample, resulting in 95 observed strata; all 96 strata were represented in the SWEMWBS analytic sample.

**Table S7. Distribution of strata and participants by stratum size**

| **Stratum size** | **RCADS strata, n (%)** | **RCADS participants, n (%)** | **SWEMWBS strata, n (%)** | **SWEMWBS participants, n (%)** |
| --- | --- | --- | --- | --- |
| <5 | 17 (17.9) | 49 (0.5) | 15 (15.6) | 41 (0.4) |
| 5–9 | 13 (13.7) | 99 (1.0) | 13 (13.5) | 95 (0.8) |
| 10–19 | 17 (17.9) | 243 (2.5) | 16 (16.7) | 239 (2.1) |
| ≥20 | 48 (50.5) | 9,328 (96.0) | 52 (54.2) | 11,283 (96.8) |
| **Total** | **95 (100.0)** | **9,719 (100.0)** | **96 (100.0)** | **11,658 (100.0)** |

Although only 50.5% of observed strata for anxiety and depressive symptoms and 54.2% for mental wellbeing contained at least 20 participants, the vast majority of participants belonged to these larger strata (96.0% and 96.8%, respectively). Strata containing fewer than 20 participants therefore accounted for only 4.0% and 3.2% of participants, respectively.

**Supplementary Section 2: Quantitative results**

**Table S8. Descriptive statistics for outcome-specific analytic samples**

| **Variable** | **Category** | **RCADS n (%)** | **RCADS outcome** | **SWEMWBS n (%)** | **SWEMWBS outcome** |
| --- | --- | --- | --- | --- | --- |
| **Overall** | Mean | **9,719 (100.0)** | **18.84 (14.25)** | **11,658 (100.0)** | **22.18 (4.47)** |
|  | Median |  | 16 (8–27) |  | 21.54 (19.25–25.03) |
|  | Observed range |  | 0–75 |  | 7–35 |
| **Gender** | Female | 5,113 (52.6) | 23.15 (14.95) | 6,137 (52.6) | 21.28 (4.17) |
|  | Male | 4,606 (47.4) | 14.06 (11.69) | 5,521 (47.4) | 23.17 (4.58) |
| **Ethnicity** | Asian or Asian British | 4,466 (46.0) | 16.79 (13.46) | 5,110 (43.8) | 22.37 (4.59) |
|  | Black, Black British, Caribbean or African | 424 (4.4) | 17.08 (12.80) | 509 (4.4) | 23.23 (4.93) |
|  | Mixed/Other | 683 (7.0) | 20.11 (14.71) | 842 (7.2) | 22.11 (4.51) |
|  | White | 4,146 (42.7) | 21.02 (14.78) | 5,197 (44.6) | 21.89 (4.26) |
| **FSM eligibility** | No | 7,147 (73.5) | 18.53 (14.00) | 8,450 (72.5) | 22.38 (4.45) |
|  | Yes | 2,572 (26.5) | 19.71 (14.86) | 3,208 (27.5) | 21.63 (4.48) |
| **Religion** | No religion | 3,229 (33.2) | 20.90 (14.71) | 4,040 (34.7) | 21.78 (4.26) |
|  | Islam | 4,608 (47.4) | 16.75 (13.47) | 5,287 (45.4) | 22.38 (4.66) |
|  | Christianity/Other | 1,882 (19.4) | 20.43 (14.56) | 2,331 (20.0) | 22.40 (4.33) |
| **Migration status** | Born in UK | 8,303 (85.4) | 18.93 (14.33) | 9,950 (85.4) | 22.14 (4.43) |
|  | Born outside UK | 1,416 (14.6) | 18.31 (13.75) | 1,708 (14.7) | 22.40 (4.66) |
| **Age, years** | Mean (SD) | **13.30 years (SD 1.06; range 12–16)** | — | **13.25 years (SD 0.96; range 12–16)** | — |

**Notes:** Values are n (%) or mean (SD), unless otherwise stated. Medians are presented with interquartile ranges. Higher RCADS-25 scores indicate greater anxiety and depressive symptoms; higher SWEMWBS scores indicate better mental wellbeing. FSM = free school meal eligibility; SD = standard deviation.

**Table S9. Intersectional strata with the 10 lowest and 10 highest model-predicted anxiety and depressive symptom scores**

| **Rank** | **Intersectional stratum** | **N** | **Observed mean** | **Additive mean** | **Model-predicted mean (95% CI)** |
| --- | --- | --- | --- | --- | --- |
| **10 lowest predicted scores (indicative of fewer anxiety and depressive symptoms)** | | | | | |
| 1 | Male \| Black, Black British, Caribbean or African \| No FSM \| Islam \| Born outside UK | 13 | 9.77 | 10.23 | 10.18 (6.94, 13.41) |
| 2 | Male \| Black, Black British, Caribbean or African \| FSM \| Islam \| Born outside UK | 13 | 15.31 | 11.31 | 11.80 (8.56, 15.04) |
| 3 | Male \| Asian or Asian British \| No FSM \| Islam \| Born UK | 1,185 | 11.93 | 11.95 | 11.93 (10.43, 13.44) |
| 4 | Male \| Mixed/Other \| No FSM \| Islam \| Born outside UK | 15 | 11.40 | 12.74 | 12.56 (9.49, 15.62) |
| 5 | Male \| Black, Black British, Caribbean or African \| No FSM \| Christianity/Other \| Born outside UK | 78 | 13.03 | 12.52 | 12.75 (10.11, 15.39) |
| 6 | Male \| Black, Black British, Caribbean or African \| FSM \| Christianity/Other \| Born UK | 27 | 8.63 | 14.05 | 12.83 (9.79, 15.87) |
| 7 | Male \| Mixed/Other \| FSM \| Islam \| Born outside UK | 32 | 10.34 | 13.82 | 12.93 (10.02, 15.85) |
| 8 | Male \| Asian or Asian British \| FSM \| Islam \| Born UK | 401 | 13.05 | 13.03 | 13.05 (11.24, 14.86) |
| 9 | Male \| Black, Black British, Caribbean or African \| No FSM \| Christianity/Other \| Born UK | 37 | 13.54 | 12.97 | 13.13 (10.24, 16.03) |
| 10 | Male \| Asian or Asian British \| FSM \| Islam \| Born outside UK | 91 | 13.86 | 12.59 | 13.21 (10.79, 15.63) |
| **10 highest predicted scores (indicative of greater anxiety and depressive symptoms)** | | | | | |
| 1 | Female \| White \| FSM \| No religion \| Born UK | 310 | 28.84 | 27.42 | 28.51 (26.61, 30.42) |
| 2 | Female \| White \| FSM \| Christianity/Other \| Born UK | 102 | 28.94 | 26.16 | 27.61 (25.23, 30.00) |
| 3 | Female \| White \| FSM \| No religion \| Born outside UK | 23 | 28.91 | 26.97 | 27.35 (24.44, 30.26) |
| 4 | Female \| Mixed/Other \| FSM \| No religion \| Born UK | 52 | 27.56 | 27.03 | 27.22 (24.46, 29.98) |
| 5 | Female \| Asian or Asian British \| FSM \| No religion \| Born UK | 12 | 37.75 | 25.79 | 27.15 (24.01, 30.30) |
| 6 | Female \| White \| No FSM \| Christianity/Other \| Born UK | 429 | 26.93 | 25.08 | 26.60 (24.80, 28.40) |
| 7 | Female \| White \| No FSM \| No religion \| Born outside UK | 52 | 27.37 | 25.89 | 26.42 (23.74, 29.09) |
| 8 | Female \| Mixed/Other \| No FSM \| No religion \| Born UK | 51 | 26.47 | 25.95 | 26.13 (23.39, 28.87) |
| 9 | Female \| Mixed/Other \| FSM \| Christianity/Other \| Born UK | 20 | 27.05 | 25.77 | 26.00 (23.01, 28.98) |
| 10 | Female \| White \| No FSM \| No religion \| Born UK | 1,054 | 25.86 | 26.34 | 25.90 (24.34, 27.46) |

**Note.** Predicted scores combine the fixed-effects predictions and empirical Bayes predictions of stratum-level random effects from the additive I-MAIHDA model. Higher RCADS scores indicate greater anxiety and depressive symptoms. Approximate 95% confidence intervals were calculated as the predicted mean ±1.96 times the combined standard error, estimated as the square root of the sum of the squared standard errors of the fixed and random components, assuming zero covariance. Rankings are restricted to strata with more than 10 participants in accordance with disclosure requirements. FSM = free school meal eligibility.

**Table S10. Intersectional strata with the 10 lowest and 10 highest model-predicted mental wellbeing scores**

| **Rank** | **Intersectional stratum** | **N** | **Observed mean** | **Additive predicted mean** | **Model-predicted mean (95% CI)** |
| --- | --- | --- | --- | --- | --- |
| **10 lowest predicted scores (lower wellbeing)** | | | | | |
| 1 | Female \| White \| FSM \| No religion \| Born UK | 422 | 19.55 | 20.01 | 19.71 (19.24–20.18) |
| 2 | Female \| White \| FSM \| No religion \| Born outside UK | 25 | 20.19 | 19.93 | 19.96 (19.29–20.63) |
| 3 | Female \| Mixed/Other \| FSM \| No religion \| Born UK | 72 | 19.85 | 20.27 | 20.17 (19.51–20.83) |
| 4 | Female \| Asian or Asian British \| FSM \| No religion \| Born UK | 15 | 20.39 | 20.24 | 20.25 (19.52–20.98) |
| 5 | Female \| White \| FSM \| Christianity/Other \| Born outside UK | 45 | 20.23 | 20.68 | 20.61 (19.94–21.27) |
| 6 | Female \| White \| FSM \| Christianity/Other \| Born UK | 135 | 20.35 | 20.75 | 20.61 (20.03–21.18) |
| 7 | Female \| White \| No FSM \| No religion \| Born outside UK | 63 | 21.09 | 20.66 | 20.75 (20.12–21.38) |
| 8 | Female \| Asian or Asian British \| No FSM \| No religion \| Born outside UK | 11 | 20.02 | 20.90 | 20.86 (20.11–21.60) |
| 9 | Female \| Mixed/Other \| No FSM \| No religion \| Born UK | 61 | 20.40 | 21.00 | 20.87 (20.21–21.54) |
| 10 | Female \| Asian or Asian British \| No FSM \| No religion \| Born UK | 16 | 20.07 | 20.97 | 20.91 (20.21–21.62) |
| **10 highest predicted scores (higher wellbeing)** | | | | | |
| 1 | Male \| Black, Black British, Caribbean or African \| No FSM \| Christianity/Other \| Born outside UK | 97 | 25.02 | 24.44 | 24.61 (23.95–25.27) |
| 2 | Male \| Black, Black British, Caribbean or African \| No FSM \| Islam \| Born outside UK | 14 | 24.12 | 24.50 | 24.48 (23.70–25.25) |
| 3 | Male \| Black, Black British, Caribbean or African \| No FSM \| Christianity/Other \| Born UK | 43 | 24.18 | 24.51 | 24.46 (23.76–25.17) |
| 4 | Male \| Black, Black British, Caribbean or African \| FSM \| Christianity/Other \| Born UK | 30 | 25.53 | 23.79 | 23.98 (23.25–24.71) |
| 5 | Male \| Mixed/Other \| No FSM \| Islam \| Born UK | 64 | 24.21 | 23.78 | 23.87 (23.21–24.53) |
| 6 | Male \| Mixed/Other \| No FSM \| Islam \| Born outside UK | 15 | 25.26 | 23.71 | 23.80 (23.08–24.52) |
| 7 | Male \| Black, Black British, Caribbean or African \| FSM \| Christianity/Other \| Born outside UK | 23 | 24.46 | 23.71 | 23.78 (23.05–24.50) |
| 8 | Male \| Black, Black British, Caribbean or African \| FSM \| Islam \| Born outside UK | 16 | 23.76 | 23.77 | 23.77 (23.00–24.54) |
| 9 | Male \| Mixed/Other \| No FSM \| Christianity/Other \| Born UK | 52 | 23.81 | 23.72 | 23.74 (23.08–24.40) |
| 10 | Male \| Asian or Asian British \| No FSM \| Christianity/Other \| Born outside UK | 30 | 24.40 | 23.62 | 23.71 (23.02–24.40) |

**Note.** Predicted scores combine the fixed-effects predictions and empirical Bayes predictions of stratum-level random effects from the additive I-MAIHDA model. Higher SWEMWBS scores indicate greater mental wellbeing. Approximate 95% confidence intervals were calculated as the predicted mean ±1.96 times the combined standard error, estimated as the square root of the sum of the squared standard errors of the fixed and random components, assuming zero covariance. Rankings are restricted to strata with more than 10 participants in accordance with disclosure requirements. FSM = free school meal eligibility.

**Table S11. Intersectional strata with the largest departures from additive expectations for anxiety and depressive symptoms**

| **Rank** | **Intersectional stratum** | **N** | **Additive predicted mean** | **Predicted mean** | **Residual effect (95% CI)** |
| --- | --- | --- | --- | --- | --- |
| **10 strata with largest negative residuals (fewer symptoms than expected)** | | | | | |
| 1 | Male \| White \| No FSM \| No religion \| Born UK | 1,048 | 17.12 | 14.77 | **−2.35 (−3.12, −1.59)** |
| 2 | Female \| Black \| No FSM \| Christianity/Other \| Born outside UK | 85 | 21.74 | 19.96 | −1.78 (−3.72, 0.16) |
| 3 | Female \| Asian or Asian British \| FSM \| Islam \| Born UK | 519 | 22.25 | 20.51 | **−1.74 (−2.79, −0.70)** |
| 4 | Male \| White \| FSM \| No religion \| Born UK | 348 | 18.20 | 16.59 | **−1.61 (−2.84, −0.37)** |
| 5 | Female \| Asian or Asian British \| No FSM \| Islam \| Born UK | 1,514 | 21.17 | 19.73 | **−1.44 (−2.09, −0.79)** |
| 6 | Female \| White \| FSM \| Christianity/Other \| Born outside UK | 36 | 25.71 | 24.34 | −1.37 (−3.65, 0.91) |
| 7 | Male \| Black \| FSM \| Christianity/Other \| Born UK | 27 | 14.05 | 12.83 | −1.22 (−3.58, 1.15) |
| 8 | Male \| White \| FSM \| No religion \| Born outside UK | 21 | 17.75 | 16.86 | −0.89 (−3.31, 1.54) |
| 9 | Male \| Mixed/Other \| FSM \| Islam \| Born outside UK | 32 | 13.82 | 12.93 | −0.89 (−3.20, 1.43) |
| 10 | Female \| Asian or Asian British \| No FSM \| Christianity/Other \| Born outside UK | 33 | 23.01 | 22.14 | −0.87 (−3.18, 1.43) |
| **10 strata with largest positive residuals (more symptoms than expected)** | | | | | |
| 1 | Male \| Asian or Asian British \| No FSM \| Islam \| Born outside UK | 193 | 11.51 | 13.61 | **2.10 (0.57, 3.63)** |
| 2 | Male \| White \| FSM \| Christianity/Other \| Born UK | 91 | 16.94 | 18.71 | 1.76 (−0.15, 3.67) |
| 3 | Female \| White \| No FSM \| Christianity/Other \| Born UK | 429 | 25.08 | 26.60 | **1.52 (0.38, 2.65)** |
| 4 | Female \| White \| FSM \| Christianity/Other \| Born UK | 102 | 26.16 | 27.61 | 1.45 (−0.40, 3.31) |
| 5 | Female \| Asian or Asian British \| FSM \| No religion \| Born UK | 12 | 25.79 | 27.15 | 1.36 (−1.17, 3.89) |
| 6 | Female \| White \| FSM \| No religion \| Born UK | 310 | 27.42 | 28.51 | 1.09 (−0.20, 2.39) |
| 7 | Female \| Mixed/Other \| No FSM \| Christianity/Other \| Born UK | 44 | 24.69 | 25.53 | 0.84 (−1.37, 3.05) |
| 8 | Female \| White \| No FSM \| Christianity/Other \| Born outside UK | 54 | 24.63 | 25.42 | 0.79 (−1.35, 2.92) |
| 9 | Male \| White \| No FSM \| Christianity/Other \| Born outside UK | 57 | 15.42 | 16.14 | 0.72 (−1.39, 2.84) |
| 10 | Male \| Asian or Asian British \| FSM \| Islam \| Born outside UK | 91 | 12.59 | 13.21 | 0.63 (−1.28, 2.54) |

**Note.** Residual effects represent departures from the outcome expected from the additive fixed effects of gender, ethnicity, FSM eligibility, religion and migration status. Negative residuals indicate fewer anxiety and depressive symptoms than expected, and positive residuals indicate greater symptoms than expected. Approximate 95% confidence intervals were calculated as the empirical Bayes prediction of the stratum-level random effect ±1.96 times its estimated standard error. Rankings are restricted to reportable strata (N >10), irrespective of whether confidence intervals exclude zero. Bold indicates confidence intervals excluding zero. FSM = free school meal eligibility.

**Table S12. Intersectional strata with the largest departures from additive expectations for mental wellbeing**

| **Rank** | **Intersectional stratum** | **N** | **Additive predicted mean** | **Predicted mean** | **Residual effect (95% CI)** |
| --- | --- | --- | --- | --- | --- |
| **10 strata with largest negative residuals (lower wellbeing than expected)** | | | | | |
| 1 | Male \| Asian or Asian British \| No FSM \| Islam \| Born UK | 1,316 | 23.75 | 23.33 | **−0.42 (−0.64, −0.20)** |
| 2 | Female \| White \| FSM \| No religion \| Born UK | 422 | 20.01 | 19.71 | −0.29 (−0.62, 0.04) |
| 3 | Male \| Asian or Asian British \| No FSM \| Islam \| Born outside UK | 228 | 23.68 | 23.40 | −0.28 (−0.67, 0.11) |
| 4 | Male \| White \| FSM \| Christianity/Other \| Born UK | 125 | 22.73 | 22.52 | −0.21 (−0.66, 0.23) |
| 5 | Female \| White \| No FSM \| Christianity/Other \| Born UK | 518 | 21.48 | 21.27 | −0.21 (−0.52, 0.10) |
| 6 | Male \| Mixed/Other \| FSM \| No religion \| Born UK | 37 | 22.25 | 22.10 | −0.15 (−0.66, 0.36) |
| 7 | Female \| White \| FSM \| Christianity/Other \| Born UK | 135 | 20.75 | 20.61 | −0.14 (−0.58, 0.29) |
| 8 | Male \| White \| No FSM \| Christianity/Other \| Born outside UK | 76 | 23.39 | 23.25 | −0.14 (−0.62, 0.34) |
| 9 | Female \| Mixed/Other \| No FSM \| No religion \| Born UK | 61 | 21.00 | 20.87 | −0.12 (−0.61, 0.37) |
| 10 | Female \| Black \| No FSM \| Islam \| Born outside UK | 19 | 22.51 | 22.40 | −0.12 (−0.64, 0.41) |
| **10 strata with largest positive residuals (higher wellbeing than expected)** | | | | | |
| 1 | Male \| White \| No FSM \| No religion \| Born UK | 1,296 | 22.72 | 23.27 | **0.55 (0.34, 0.77)** |
| 2 | Female \| Asian or Asian British \| FSM \| Islam \| Born UK | 601 | 21.04 | 21.32 | 0.28 (−0.01, 0.57) |
| 3 | Female \| White \| No FSM \| No religion \| Born UK | 1,296 | 20.73 | 20.97 | **0.24 (0.02, 0.46)** |
| 4 | Male \| Mixed/Other \| FSM \| Islam \| Born UK | 55 | 23.05 | 23.28 | 0.23 (−0.26, 0.73) |
| 5 | Female \| Asian or Asian British \| No FSM \| Christianity/Other \| Born outside UK | 42 | 21.64 | 21.84 | 0.20 (−0.31, 0.71) |
| 6 | Male \| Black \| FSM \| Christianity/Other \| Born UK | 30 | 23.79 | 23.98 | 0.20 (−0.32, 0.71) |
| 7 | Male \| Black \| No FSM \| Christianity/Other \| Born outside UK | 97 | 24.44 | 24.61 | 0.17 (−0.30, 0.63) |
| 8 | Female \| Asian or Asian British \| FSM \| Christianity/Other \| Born UK | 13 | 20.99 | 21.14 | 0.15 (−0.38, 0.69) |
| 9 | Female \| Asian or Asian British \| No FSM \| Christianity/Other \| Born UK | 81 | 21.71 | 21.85 | 0.14 (−0.33, 0.62) |
| 10 | Female \| Asian or Asian British \| FSM \| Islam \| Born outside UK | 98 | 20.97 | 21.08 | 0.11 (−0.35, 0.57) |

**Note.** Residual effects represent departures from the outcome expected from the additive fixed effects of gender, ethnicity, FSM eligibility, religion and migration status. Negative residuals indicate poorer mental wellbeing than expected, and positive residuals indicate better wellbeing than expected. Approximate 95% confidence intervals were calculated as the empirical Bayes prediction of the stratum-level random effect ±1.96 times its estimated standard error. Rankings are restricted to reportable strata (N >10), irrespective of whether confidence intervals exclude zero. Bold indicates confidence intervals excluding zero. FSM = free school meal eligibility.

**Supplementary Section 3 : Materials for qualitative data collection**

**WORKSHOP session 1 – 1 hour 45 minutes (5pm – 7pm)**

**Objective 1:** To create an extensive list of all the possible ‘factors’ (i.e., social categories, contexts and their intersections) that young people see as the most important for their mental health.

**Objective 2:** Young people to sort those factors into groups or a map that ‘make the most sense’ to them, the groups do not need to be labelled at this stage.

| **Activity and time** | **Details** | **Resources** |
| --- | --- | --- |
| **Set up – 15 minutes** | - Arrival, refreshments available - Complete anonymous demographics form - Welcome   Staff to introduce themselves – Name, organisation, role, background.  Invite all group to introduce selves, Name, age  All group to do a simple ‘If you were to describe how you are feeling today using a season, which one and favourite season and why’ question, get the ice breaking slowly going – no pressure, be as vague, or specific as you want.    **Presentation slides:**   - Introduction to the study, what are mental health inequalities and aims for the workshop - Clean set up to establish expectations – clarify roles and expectations, group guidelines for the day, establish consent, explain notes will be taken, photos will be taken, but not of faces and why. - **Content warning:** Talking about mental health today...explain procedures/support measures. - **Group Guidelines & Checklist** | Slides  Space |
| **Warm up – 10 - minutes** | *Icebreaker involving a line and asking people to put themselves on the line related to how much they like things (do not need to do all the below, it's purely about time, but always do the last one).*   - How much they like sweet V savoury food - How much they like pizza V pasta - How much they like being outdoors V indoors - How much they like playing sport V watching sport - Having lots of friends V having a few close friends - Our mental health is impacted mostly nature (pre-wiring and is influenced by genetic inheritance and other biological factors) or nurture (influence of external factors, such as where we live, school experience etc)? - Participants think of some... | **Space** |
| **Activity 1 - 35 minutes** | **What are identity characteristics, factors and social circumstances? (15 minutes)**   1. *Using flipchart paper, in groups (3 or more groups, depending on numbers), explain we are going to create some fictional young people.* 2. *Split groups up, using ‘fruits method’ - Plum, pear, peach, cherry, coconut, cantaloupe.* 3. **INSTRUCTIONS ACTIVITY -** Group is going to start by drawing a young person, then either by drawing or writing, they are going to give this person some characteristics, factors and social circumstances (or all the different ‘factors’ that make up a person) using some prompts on slide....      - *Name, age to start (between 16 – 21)* - *What is their gender? What is their race/ethnicity? What is their age? Do they have a religion? What is their sexuality? Do they have a disability?* - *Do they have a job? What education have they had? Do they have the money to cover living costs?* - *Where do they live? Is it a city or rural? Is there a strong community? What are the homes like? What is the street/environment like? Are there any parks nearby? Are the streets clean?* - *Who and how many people do they live with? Do they get along? Do they look after anybody?* - *Do they experience discrimination? In what way? Do they feel safe where they live and spend time?* - *Do they feel represented in their community? And why/how?* - *What/are they receiving any services/are they a part of any clubs etc?*     Once these are completed, stick the flip chart paper on a wall somewhere.   **Intersectionality presentation**   - Do short presentaiton - Show video [Intersectionality and health explained](https://www.youtube.com/watch?v=rwqnC1fy_zc&t=3s)     **ACTIVITY!**  **Is intersectionality at play in the young person's life? How?**  Ask the participants to select two characteristics and factors of their young person. Ask them to think about how these two factors might work together to impact on the character’s life. (Give them an example? Discrimination power and privilege).    *Write these on a post-it note and put them on the wall? Or just have people read them out?*  *In pairs?* | **Flipchart Paper**  **Pens & Markers**  **Slide**                                                        **Slide**  **Post-it notes** |
| **Break** | **5 minutes** |  |
| **Activity 2**    **40 Mins** | **What could impact a young person's mental health?**     1. Invite participants to move round to the ‘next young person’ so they are moving to a new young person. 2. Get to know this new young person, and in their groups, discuss if there are some characteristics, factors, contexts or circumstances of this young person’s life, that ‘go together’ somehow, we will call them ‘groups’. 3. Come up with a name for these groups, a word or few, that sums up WHY you have put them together or how/what way do these elements intersect? 4. Go around other ‘young people’ and discuss why you have come up with these groupings – why have you chosen them together and how might they play out in relation to mental health? 5. Once you have done this exercise in the group, we will then invite everyone to go look at all young people and see if they can come up with some other groups or add different things to already formed groups. 6. Use prompts below to ask participants extra questions     **Timings**  **5 mins - explaining**  **10 mins - 1^st^ young person**  **10 mins - all young people**    **Prompts for staff to tell group to help them**   - *You can think about the identity characteristics, factors and circumstances (all the possible factors we discussed), but also anything that comes to mind. Facilitators will give some example ideas.* - *Why do some young people experience worse mental health than others? Think of all the possible ideas why that you can think of.* - *Think about whether there are some groups of young people who might have mental health problems and others don’t. You can think of your own or friends’ experiences, but you don’t have to.* | **Card/coloured paper**  **Pens**  **Sticky wall** |

**WORKSHOP session 2 – 1 hour 45 minutes (5pm – 6.45pm)**

**Objective 1**: Assess how strongly each person feels about each factor

**Objective 2:** Discuss the possible pathways from each of the factors or clusters to mental health outcomes. Rank the clusters in terms of importance for mental health.

| **Activity and time** | **Details** | **Resources needed** |
| --- | --- | --- |
| **Re-warm up**  **10 minutes** | **Short activity to get back in the frame of mind?** |  |
| **10 minutes** | **What did yesterday make you think about? - One word** |  |
| **Activity 1 - 20 minutes** | **Ranking the Groups**    Why we are doing this. So we got you to explore some of this with characters yesterday, now we are going to think about you all and young people in Bradford specifically. Why? This will help us decide what we look at in different datasets. We’ll also write up a report about what we spoke about.    So our next activity we want you to think about these different things that we can look at in terms of mental health in Age or Wonder and the other datasets.     1. We have listed here several of the things that we can measure in Age or Wonder or the other datasets we will be using. We’ll be looking at if these make a difference for mental health. To help us prioritise what to look at, you are going to think about your own mental health and think about what is important for it. This could be considerations we spoke about yesterday, but it’s thinking about issues related to these things, do they impact your mental health. We don’t need to think about them ‘going together’ at this stage – you could put all of your votes on one. Remember to think about both things going for young people and against them – we all have a mix of both.      2. Using Stickers      - Give each participant 5 stickers and invite them to score what they think are the most important groups that influence for YOUR mental health. They can delegate their stickers as they wish.   E.g., give 1, all 5, give 5, 1 each, 2 & 3 etc and so on.   - Add up scores - Group discussion about the scoring – surprising? What do we think is going on here? What about the one’s that don’t have any votes - 1 vote for the character groups – discuss that a bit      3. **Facilitator feedback on results – most common factors, ones that weren’t considered, asking a few people to comment on their choices** | **Sticky wall**  **Circle Stickers** |
| **Break** | **10 minutes** |  |
| **Activity 2 – 30 minutes** | **Prioritising YOUR intersections for young people in Bradford**   1. In your tables, have a 10 minute discussion what you think impacts on your (or young people generally in Bradford) mental health (positively or negatively) – you don’t have to disclose anything you don’t want to, you can speak about young people/friends generally if you want to. 2. Feedback what you – what did your table talk about, were there similarities and differences in what you spoke about, do these things apply in all places to the same extent (e.g., at home/school/on the street). |  |
| **Activity 3 – 20 minutes** | **Mental Health Character Journey Mapping of Young People**   1. Explain that we are now going to go back to our Young People and in your groups, discuss and draw on flip chart paper, a pathway of how 2 or more of their factors, could influence their mental health pathway – can be good or bad mental health  - How would this young person develop to improve/develop/maintain a happy and healthy life? First 3 months / a year / life ... - Revisit the character created at the start & choose 3+ factors that character has - Thinking about strengths and assets – what about the factors might be positive for mental health - Each group will present a journey map that they created | **Flip chart paper**  **Markers** |
| **Close – 5 minutes** | - Facilitators to outline next steps in the study - Thank participants for their time and engagement and encourage participants to attend the next workshop – **hand out voucher codes** - We will send a summary of the ‘findings’ as soon as we can. - Debrief with youth workers to get feedback on the session and identify any concerns - Mention signposting organisations you can reach out to if you need to, would like to. - We will be coming back to Voyage later in the year, to do some reflective recordings of today. | Slides |

**Reflective interview topic guide**

The reflective interviews were designed to be participant led as possible, so each drew upon the themes and concepts of most interest to the participant. For example, if they wanted to talk about racial discrimination or gendered expectations, the researcher followed those lines of enquiry to help shape the themes that were already being generated. Broad starter questions were used to guide the conversation:

- What are you initial thoughts about the themes in the summary report you were sent?
- Do you think it reflective what we spoke about in the workshops?
- Did anything surprise you?
- Was there anything you would like to add more detail to?

The researcher went through each draft theme and pull out elements and ask if the participant feels they are reflective of their experience, inviting them to challenge and add more detail.

- Do you think the variables we have chosen to look at in Age of Wonder are useful, would you choose any others?

**Online participatory workshop plan**

**Workshop Plan: Interpreting Intersectional Patterns in Young People's Mental Health**

**MAIN ROOM – 10 minutes**

**People coming onto the call - Laura**

- Banana quiz as people enter
- Feelings check in

Co-facilitators to – prepare the breakout rooms and be on hand for things in the chat.

**Aims of the session & and housekeeping - Laura**

This session aims to work with young people to help us make sense of patterns we have found in survey data about young people’s mental health. This is part of the MOSAIC study, which some of you have been part of previously, where we have looked at survey data and had group and one-to-one conversations with young people about mental health inequalities. So today is one part of that puzzle. If you want to read more about the wider project, please look at the QR code or on AYPH’s website for our first report. If you would like to be part of more health and young people projects across the UK, there is an option to join AYPH, which you can get more info from me after this session.

We want to:

- explore whether the patterns we found resonate with young people’s experiences and observations;
- understand what researchers should consider when interpreting differences in mental health between social groups;
- identify important aspects of young people’s lives that are not captured by the categories in our survey

**We are not asking young people to explain why particular groups have better or worse mental health, or to speak on behalf of a whole group.** We are interested in your perspectives on what might be important to consider, what the numbers might miss, and what researchers should avoid assuming.

**Ground rules**

You will all have read the information sheet and signed the consent form. Just to remind you of a few important things before we start.

- We are going to be doing activities and discussion about mental health. You don’t need to speak about anything that you do not want to.
- We’ll be talking about things like mental health, gender, race and religion. Some of these conversations can feel difficult, and it’s okay to get things wrong. You might use the wrong word, make an assumption or stereotype without realising it, or accidentally misgender someone. We’d rather you feel able to ask questions and share what you think so that we can talk about it and learn together. We just ask that everyone is respectful and willing to listen and reflect if someone sees something differently. Deliberately offensive, discriminatory or hurtful language isn’t okay
- Please stay on mute if not speaking. Cameras on is great if you are able to.
- You can withdraw from the study at any time. If you jump off the call, please email us to let us know you’re okay.
- If there is anything you’d like to speak to us about privately, you can send one of us a message on the chat function and we can have a private chat
- We will be recording the discussions so we can easily write things up. We might use quotes but you will not be identified – nobody will be able to tell what you said
- Please do not repeat what other people say to others outside of this group. We are agreeing to maintain the confidentiality of everyone.
- We don’t have much time so will keep things moving. And we’ll dive right in in the breakout rooms.

**START RECORDING**

**Activity 1 — What do five things tell us?**

**20 minutes**

**Staying in main room**

**Note for all the activities:** We're not asking you to explain why a whole group of young people has better or worse mental health. Nobody here is expected to speak for everyone who shares an identity or background. We're interested in what you think researchers should consider when they see patterns like these, what the numbers might miss, and what we shouldn't assume.

A fictional young person: **Zarah, 14,** Female, Asian/Asian British, Eligible for free school meals, Muslim, Born in the UK

**PART 1: Zarah**

1. Imagine these are the only five things our survey tells us about Zara. What do they tell us about her life?
2. What don't they tell us?

Invite participants to say a little bit about what the wrote or if they have more to add

Example discussion questions and prompts. You don’t need to use them all and can be led by the young people.

- Does anyone want to speak a bit about what they put?
- Which of these things might matter for Zhara’s mental health?

**PART 2: Aisha**

3. This is Aisha. Aisha ticked exactly the same five boxes as Zarah. But Aisha is struggling with her mental health. What could be different about their lives that these five boxes don't capture?

Encourage a final short discussion about what people have written and why if there is time.

**Activity 2 — Making sense of the patterns**

**Break-out rooms - 20 minutes**

**Icebreaker – a couple of minutes**

Everyone come off mute and go round in quick succession saying their name and what they had for lunch.

- Breakout room leaders – Laura, Gemma, Yushi

**START YOUR BREAKOUT ROOM RECORDING**

**Pattern A - 10 minutes**

Say the following and paste in the chat:

One pattern we found across lots of different groups, **girls and young women** tended to report more anxiety and depression and lower wellbeing than boys and young men.

- **What are some of the different things we would need to think about before trying to understand a pattern like this?**

Guided discussion and prompts if needed (don’t include the chat).

General prompts:

- Are there experiences or pressures affecting young people of different genders that these survey measures might not fully capture?
- Could it be about differences in what people experience?
- Could expectations placed on young people matter?
- Could it be about how people understand or talk about mental health?
- Could questionnaires themselves matter?
- Could school, family, friendships or where someone lives matter?
- Then introduce the crucial counter-question:
- Might some of these things matter differently depending on someone's ethnicity, religion, money, family, school or where they live?

**Pattern B – 10 minutes**

Say the following and paste in the chat:

In our study, young people in our broad Asian/Asian British category tended to report better mental health on some questionnaire measures than White young people.

**“What would researchers need to think about before interpreting a finding like this?”**

Prompts (not included in the chat):

- What would you want to know about the young people's everyday lives?
- Could family or community matter? Could they matter in different ways for different people?
- Could experiences of racism or discrimination be relevant?
- Could where someone lives or goes to school change their experience?
- Could people have different ways of understanding, talking about or answering questions about mental health?
- What shouldn't we assume from this finding?
- If a researcher looked at these results and simply concluded, ‘Asian young people have better mental health than White young people’, would you be satisfied with that? Why or why not? What would you want them to know before saying that?

**Everyone will be brought back into the main room at 18.25**

**Wrap up - Laura**

5 minutes

Finish these sentences in the chat:

1. The numbers are useful because…
2. The numbers can't tell us…
3. One thing you’ve found interesting from today...

Thank you everyone for participating. You’ll receive your voucher code via email shortly. If you have any questions, please get in touch.

**Selection and operationalisation of intersectional dimensions.**

 The selection of social dimensions for the quantitative analysis was informed by intersectionality theory, existing evidence on adolescent mental health inequalities, and findings from the initial participatory workshops with young people. During these workshops, participants explored how different social positions and structural conditions intersected to shape their experiences of mental health and wellbeing. We used a ‘sticky wall exercise’ where we had a range of social determinants on a wall and participants could allocate five stickers to the determinants they felt were most important to young people’s mental health inequalities. Discussions and prioritisation exercises helped identify dimensions considered particularly relevant by young people, which were subsequently considered alongside the availability and suitability of measures in the Age of Wonder survey.

This was an iterative process involving decisions about which dimensions could be meaningfully represented in the quantitative analysis and how they should be operationalised. Gender, ethnicity, socioeconomic circumstances, religion and migration status were selected based on their theoretical and empirical relevance and the availability of suitable survey measures. Other dimensions raised during the workshops were considered but not included. For example, caring responsibilities were highly prioritised by young people but could not be adequately represented using the available measures. Participants also distinguished between culture, religion and ethnicity, highlighting the limitations of treating these as interchangeable categories. Disability was identified as another important dimension for future investigation. Some of these dimensions we intend on exploring in further analyses.

Operationalisation required further pragmatic decisions, including combining categories to ensure sufficient observations within intersectional strata. These decisions balanced the need to retain meaningful social distinctions with the statistical requirements of the I-MAIHDA approach. Consequently, the dimensions and categories included in the analysis should be understood as partial representations of more complex and relational social positions, rather than exhaustive measures of young people's experiences of inequality. The limitations and dilemmas related to this approach are explored in a forthcoming methodological reflection paper.
